# Complement activation fuels synovial fibroblast-mediated neutrophil activation in rheumatoid arthritis

**DOI:** 10.64898/2026.12.28.26371616

**Authors:** Anastasia-Maria Natsi, Evangelos Papadimitriou, Victoria Tsironidou, Stella Malichetoudi, Konstantinos Marmanis, Panagiotis Liakopoulos, Petros Kolovos, Stella Arelaki, Alexandra Giatromanolaki, Maria Koffa, Martina Samiotaki, Ioannis Kourtzelis, Dimitrios C. Mastellos, John D Lambris, Konstantinos Ritis, Charalampos Papagoras, Ioannis Mitroulis

**Affiliations:** Laboratory of Molecular Hematology, Department of Medicine, Democritus University of Thrace, Alexandroupolis, Greece; First Department of Internal Medicine, University Hospital of Alexandroupolis, Democritus University of Thrace, Alexandroupolis, Greece; Laboratory of Cell Biology, Proteomics and Cell Cycle, Department of Molecular Biology and Genetics, Democritus University of Thrace, Alexandroupolis, Greece; Department of Molecular Biology and Genetics, Democritus University of Thrace, Alexandroupolis, Greece; Department of Pathology, University General Hospital of Alexandroupolis, Alexandroupolis, Greece; Institute for Bioinnovation, Biomedical Sciences Research Center “Alexander Fleming”, Vari, Greece; Hull York Medical School, York Biomedical Research Institute, University of York, York, United Kingdom; National Center for Scientific Research ‘Demokritos’, Athens, Greece; Department of Pathology and Laboratory Medicine, Perelman School of Medicine, University of Pennsylvania, Philadelphia, USA

**Author notes:** These authors have contributed equally to this work (Anastasia-Maria Natsi, Evangelos Papadimitriou, Charalampos Papagoras, Ioannis Mitroulis).

**Keywords:** Rheumatoid arthritis, fibroblast-like synoviocytes, neutrophils, complement, C3, ICAM1

## Abstract

**Introduction:** Rheumatoid arthritis (RA) is a chronic autoimmune disease characterized by persistent synovial inflammation and joint destruction. Fibroblast-like synoviocytes (FLS) contribute to disease pathogenesis through interactions with immune cells. This study aimed to investigate the mechanisms of FLS-neutrophil interaction and the role of complement therein.

**Methods:** Primary FLS from RA and osteoarthritis (OA) patients were analyzed using immunofluorescence, quantitative real-time PCR, and ELISA. Publicly available single-cell RNA-sequencing datasets were reanalyzed to characterize complement-expressing fibroblasts. Neutrophil–FLS co-cultures, pharmacological inhibition, proteomic analysis, and three-dimensional (3D) hydrogel models were used to investigate neutrophil activation, adhesion, and extracellular trap (NET) formation.

**Results:** RA FLS exhibited increased complement expression and C3a generation, while *C3* fibroblasts displayed enrichment of complement- and adhesion-related pathways. RA FLS promoted contact-dependent neutrophil adhesion, reactive oxygen species production, and NET formation through ICAM1–Mac-1 interactions. Inhibition of C3 or alternative complement pathway components reduced ICAM1 expression and neutrophil activation. C3 inhibition also altered the RA FLS secretome, reducing extracellular matrix proteins associated with leukocyte adhesion and accumulation. In 3D matrices, complement inhibition, CD11b blockade, and C5a receptor antagonism reduced neutrophil accumulation. Furthermore, NET formation enhanced local complement activation, suggesting reciprocal amplification between these processes.

**Conclusions:** These findings identify complement activation as a key regulator of pathogenic neutrophil–fibroblast interactions in RA, linking cell adhesion, extracellular matrix remodeling, and NET formation. Targeting local complement activation may offer a therapeutic approach to limiting persistent synovial inflammation.

## Introduction

Rheumatoid arthritis (RA) is a chronic autoimmune disease characterized by persistent synovial inflammation and progressive joint damage leading to chronic deterioration of patient quality of life. The synovial membrane turns into an inflammatory and hyperplastic tissue, infiltrated by innate and adaptive immune cells, in addition to proliferating synoviocytes and neoangiogenesis. Fibroblast-like synoviocytes (FLS) are increasingly recognized as central pathogenic mediators rather than passive structural cells. Activated RA FLS acquire an aggressive inflammatory phenotype characterized by the production of pro-inflammatory cytokines, chemokines, matrix-degrading enzymes, and complement components, thereby shaping the inflammatory microenvironment and sustaining leukocyte recruitment and retention within the joint (1). Distinct subsets of activated FLS contribute to chronic inflammation and extracellular matrix (ECM) remodeling, while also functioning as tissue-organizing stromal cells that establish pathogenic inflammatory niches within the RA synovium (2).

Neutrophils represent a major innate immune cell population in RA synovial fluid (SF) and are rapidly recruited into inflamed joints through chemokine gradients and adhesive interactions involving endothelial cells and activated FLS (3–5). Once recruited, neutrophils release reactive oxygen species (ROS), granule-derived proteases, and neutrophil extracellular traps (NETs), which amplify synovial inflammation and promote the generation of autoantigens that perpetuate autoimmunity (6). Emerging evidence suggests that direct stromal-immune cell interactions are critical regulators of neutrophil activation within inflamed tissues.

The complement system is increasingly recognized as an important player in inflammatory arthritis through its reciprocal interaction with other humoral and cellular effectors driving inflammatory tissue priming and recurrent inflammation (7,8). Complement activation products, such as C3a and C5a, promote neutrophil activation and chemotaxis. Complement components and activation fragments are detected in RA SF, whereas FLS serve as a source for complement C3 production (9), indicating localized complement activation within the inflamed joint (10–12). In particular, the alternative complement pathway functions as a potent amplifier sustaining local complement activation, and it has been implicated in chronic tissue inflammation and leukocyte-driven pathology (7,13,14). Nevertheless, how alternative pathway activation contributes to pathogenic stromal cell phenotypes in RA remains poorly defined.

In this study, we investigated the role of complement activation in driving a neutrophil-FLS crosstalk in RA. Specifically, we studied how complement activation modulates the inflammatory phenotype of RA FLS and whether targeting C3 and specific AP components can impact direct FLS-neutrophil interactions that promote neutrophil adhesion, activation and neutrophil extracellular trap (NET) release in the context of RA.

## Materials and Methods

### 1. Patients and sampling

Patients with rheumatoid arthritis (RA), classified according to the 2010 ACR/EULAR criteria, and patients with knee osteoarthritis (OA) attending the Rheumatology or Orthopedic Clinics of the University Hospital of Alexandroupolis were enrolled. RA patients had active disease despite treatment or were completely treatment-naïve, and all had at least one joint requiring therapeutic aspiration. Patients with primary knee OA underwent knee aspiration for intra-articular therapy. Synovial tissue samples were also obtained from RA or OA patients undergoing elective joint replacement. EDTA plasma samples were also collected from enrolled participants. In total, 8 RA and 5 OA patients were included, all of whom had provided written informed consent, and the study was approved by the Ethics Committee of the University Hospital of Alexandroupolis.

### 2. Stimulation and inhibition studies in cultured cells

To investigate the regulation of complement components in FLS, control FLS were seeded in 6-well culture plates at a density of 2 × 10□ cells/well and allowed to reach 70-80% confluence before stimulation. Cells were then treated for 24 hours with tumor necrosis factor-α (TNFα; 40 ng/mL; T0157; Sigma-Aldrich) or recombinant interferon-α (rIFNα; 1000 IU/mL; H6041; Sigma-Aldrich). These cytokines were selected because they are key inflammatory mediators in RA and are known to modulate innate immune pathways. Following stimulation, mRNA expression levels of *C3*, complement factor B (*CFB*), and complement factor D (*CFD*) were quantified to determine the impact of TNFα and rIFNα on complement gene regulation in FLS

In parallel, control FLS were stimulated with native complement component C3a (500 ng/mL; HC2126; Hycult Biotech, Uden, Netherlands) for 24 hours to investigate its potential role in regulating fibroblast inflammatory activation. Following stimulation, the *ICAM1* expression was assessed to evaluate the effect of C3a on the expression of this adhesion molecule.

Concurrently, to better mimic the inflammatory joint microenvironment, control FLS were stimulated for 24 hours with 10% (v/v) OA or RA SF. This approach enabled the evaluation of complement gene induction under conditions that reflect the mixture of cytokines, chemokines, growth factors, and damage-associated molecular patterns present within the synovial milieu of OA and RA patients.

To investigate the functional contribution of complement components to the inflammatory phenotype of RA, RA FLS were seeded in 6-well plates at a density of 2 × 10□ cells/well and treated for 24 hours with either a scrambled control peptide (10 μM), the compstatin-based C3 inhibitor Cp40 (10 μM), vehicle control, Danicopan (CFD inhibitor; 1 μM; HY-117930; MedChemExpress) and Iptacopan (CFB inhibitor; 1 μM; HY-127105; MedChemExpress). Subsequently, the expression of *ICAM1* and *VCAM1*, two key adhesion molecules involved in leukocyte recruitment and retention within the inflamed synovium, was assessed by qRT-PCR to determine the impact of complement inhibition on RA FLS inflammatory activation.

### 3. Co-culture model of FLS and neutrophils

Primary FLS isolated from OA and RA patients were seeded into 24-well plates (Corning Incorporated) at 1 × 10□ cells/well in DMEM supplemented with 5% FBS and cultured for 24 h at 37 °C with 5% CO□. For immunofluorescence, FLS were also seeded into 8-well chamber slides (80806; Ibidi).

After 24 hours, freshly isolated (unstimulated) neutrophils from healthy donors were added at a 1:5 FLS-to-neutrophil ratio (≈5 × 10□ cells/well).

To investigate the mechanisms of neutrophil activation, adhesion, and NET formation, pharmacological and antibody-based inhibition studies were performed. C3 activation was blocked using Cp40 during FLS seeding and again after 24 h, with a scrambled peptide (10 μM) as control. Peptides were synthesized and purified by RP-HPLC as previously described (15).

To target the alternative complement pathway, RA FLS were treated during seeding and again after 24 h with Danicopan (CFD inhibitor; 1 μM; HY-117930; MedChemExpress) and Iptacopan (CFB inhibitor; 1 μM; HY-127105; MedChemExpress). A vehicle control was included to account for nonspecific effects.

For integrin signaling blockade, neutrophils were pre-incubated with anti-CD11b antibody (10 μg/mL; clone M1/70; 101247; BioLegend) or corresponding IgG2b isotype control (10 μg/mL; 400643; Biolegend). RA FLS were treated with anti-ICAM1 (10 μg/mL; ab2213; Abcam), or anti-VCAM1 (10 μg/mL; BBA5; R&D Systems) antibodies, with matched IgG1 isotype control (10 μg/mL; 400101; Biolegend), to disrupt integrin-ligand interactions.

To assess the requirement for direct cell contact, co-cultures were established using 0.4 μm Transwell® inserts (37024; SPL Life Sciences), allowing soluble factor exchange while preventing FLS-neutrophil direct contact.

Time-course experiments (30, 60, and 150 min) revealed a progressive increase in neutrophil activation and extracellular DNA release, with a maximal response at 150 min. Therefore, subsequent experiments were conducted for 2.5 h under standard culture conditions. Supernatants were centrifuged at 300×g for 10 min, and cleared samples were used for downstream analyses, including hydrogen peroxide quantification and quantification of NET formation.

### 4. 3D hydrogel-based invasion assay

FLS were cultured in a three-dimensional (3D) matrix to assess their ability to support neutrophil invasion and infiltration. Briefly, OA or RA FLS were seeded in chamber slides suitable for immunofluorescence staining by adding 40 µL of cell suspension per well and incubated overnight at 37°C in a humidified incubator.

The following day, VitroGel® hydrogel matrix (VHM01; TheWell Bioscience) was mixed with FBS at a 1:1 ratio, and 80 µL of the mixture was carefully added to each well to embed the cells within a 3D environment. After allowing the hydrogel to polymerize for 15 min at room temperature, 180 µL of complete culture medium was added.

Cells were maintained under these conditions for 10 days, with medium changes every other day. For experiments assessing the role of fibroblast-derived complement C3, RA FLS were treated with either scrambled control peptide (10 μM) or the C3 inhibitor Cp40 (10 μM), which was replenished at each medium change.

After approximately 10 days, freshly isolated neutrophils were either left untreated or pre-incubated for 30 min at 37°C with the C5a receptor antagonist PMX-53 (C5aRa; 10 μM), a scrambled peptide control (10 μM), an anti-CD11b blocking antibody (10 μg/mL; clone M1/70; 101247; BioLegend), or the corresponding IgG2b isotype control (10 μg/mL; 400643; BioLegend), as indicated for each experiment. Neutrophils were subsequently added to the 3D FLS cultures to establish co-culture conditions. Samples were subsequently processed for immunofluorescence staining to evaluate neutrophil infiltration/invasion and morphology within the 3D matrix.

### 5. Hydrogen Peroxide Assay (H_2_O_2_)

Hydrogen peroxide levels in co-culture supernatants were measured using the Amplex™ Red Hydrogen Peroxide/Peroxidase Assay Kit (A22188; Thermo Fisher Scientific), according to the manufacturer’s instructions. Fluorescence was measured using a PerkinElmer EnSpire plate reader (Waltham, MA, USA) with excitation at 560 nm and emission at 590 nm. Background fluorescence was recorded using DMEM alone and subtracted from each measurement. Positive and negative controls were included in each assay to ensure reliability. Hydrogen peroxide was quantified as an indicator of ROS generation during NETosis.

### 6. Single cell RNA seq

Publicly available filtered single-cell RNA sequencing (scRNA-seq) data generated by Zhang et al. (31061532) were analyzed using Seurat (v4.3.0.1). A Seurat object was created from the pre-filtered unique molecular identifier (UMI) count matrix, retaining molecules supported by ≥10 reads per UMI. Cells were further filtered to match the metadata and t-SNE coordinates provided in the original study (available at https://singlecell.broadinstitute.org/single_cell/study/SCP279/amp-phase-1?tab=scatter). Gene expression data were normalized and scaled using the NormalizeData and ScaleData functions in Seurat with default parameters (34062119).

### 7. Statistical analysis

Statistical analyses were performed using GraphPad Prism software (version 9.0, San Diego, CA, USA). Data are presented as mean ± standard error of the mean (SEM). Comparisons between two independent groups were performed using unpaired two-tailed Student’s t-tests for normally distributed data or Mann–Whitney U tests for non-normally distributed data. For paired comparisons, paired two-tailed Student’s t-tests or Wilcoxon matched-pairs signed-rank tests were applied, as appropriate. Comparisons involving three or more experimental conditions were performed using one-way analysis of variance (ANOVA) or repeated-measures (RM) one-way ANOVA for matched experimental data, followed by appropriate multiple-comparisons post hoc tests. For non-normally distributed data involving multiple groups, the Kruskal–Wallis test followed by multiple-comparisons testing was applied. Statistical significance was defined as p < 0.05, with significance levels indicated as *p < 0.05, **p < 0.01, ***p < 0.001, and ****p < 0.0001.

## Results

### FLS exhibit enhanced complement expression in rheumatoid arthritis

To study the role of complement in the inflammatory phenotype of FLS, we performed immunofluorescence analysis of C3/C3a and C3aR in FLS. We observed increased intracellular C3/C3a staining, using an anti-C3/C3a antibody (clone K13/16), in RA FLS compared to OA FLS (Fig. **1A**). Additionally, we show that, except from its localization on the plasma membrane, C3aR was detected intracellularly, partially colocalized with intracellular C3/C3a, as shown by immunofluorescence staining using an anti-C3aR antibody (clone HL2831) (Fig. **1A**).

**Figure 1.**
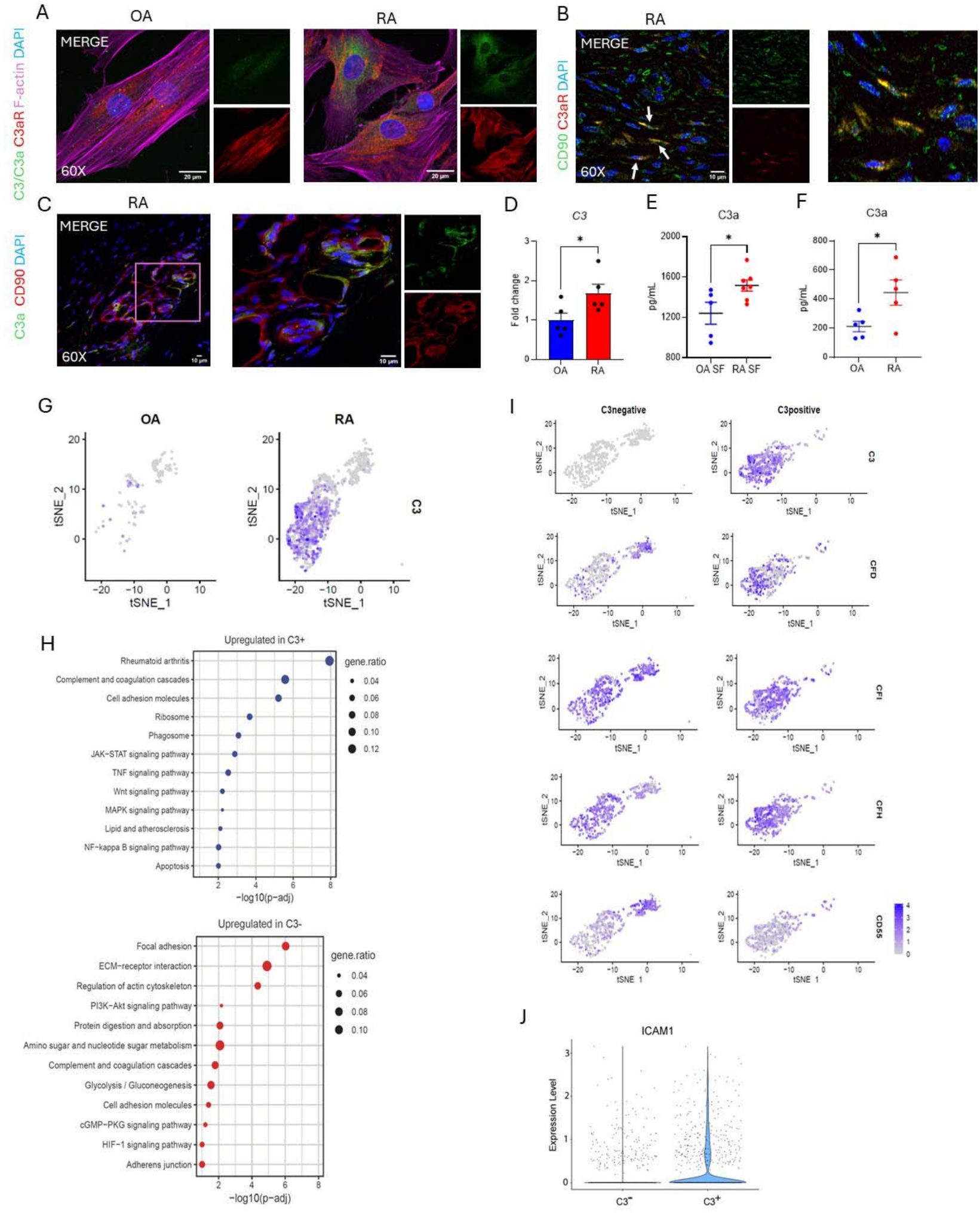
Identification of a complement-enriched C3 fibroblast subset in RA. (**A**) Representative confocal immunofluorescence images of OA and RA FLS stained for complement C3/C3a (green), C3a receptor (C3aR, red) F-actin (magenta), and nuclei (DAPI, blue). Images are representative of three independent experiments (n = 3) and acquired at 60× magnification; scale bar: 20 μm. (Β) Representative confocal immunofluorescence image of RA synovial tissue stained for CD90 (green), C3a receptor (C3aR, red), and nuclei (DAPI, blue). White arrows indicate C3aR expression in CD90 synovial fibroblasts. The right panel shows a higher-magnification view highlighting C3aR and CD90 colocalization. Images are representative of three independent RA samples (n = 3 donors). Images were acquired at 60× magnification. Scale bar: 10 μm. (**C**) Representative confocal immunofluorescence image of RA synovial tissue stained for C3a (green), CD90 (red), and nuclei (DAPI, blue). The right panel shows a higher-magnification view of the boxed region, highlighting C3a localization in CD90 synovial fibroblasts. Images are representative of three independent RA samples (n = 3 donors). Images were acquired at 60× magnification. Scale bar: 10 μm. (**D**) Quantification of C3 expression in OA and RA FLS, expressed as fold change relative to the mean of the OA FLS group. (**E**) C3a ELISA levels in OA and RA SF. (**F**) C3a ELISA levels in supernatants from OA and RA FLS cultures. (**G**) t-SNE visualization of published single-cell RNA-seq data showing the distribution of OA and RA FLS according to C3 expression. (**H**) KEGG Pathway enrichment analysis of genes identified as upregulated in C3 compared with C3 FLS. (**I**) Feature plots depicting the expression of complement pathway-related genes in C3 and C3 RA FLS identified by scRNA-seq. (**J**) Violin plot showing ICAM1 expression in C3 and C3 RA FLS from the published single-cell RNA-seq dataset. Panels D and F were analyzed using unpaired parametric t-tests; panel E using unpaired non-parametric Mann-Whitney U tests. Data are presented as mean ± SEM. *p < 0.05.

We next examined C3/C3a and C3aR expression in synovial tissue sections from patients with RA. C3aR was expressed by CD90^+^ synovial fibroblasts within the inflamed synovium (Fig. **1B**). Likewise, staining for C3a together with CD90 revealed C3a accumulation within CD90^+^ fibroblast-rich regions (Fig. **1C**). In parallel, multiplex immunofluorescence imaging demonstrated that CD90 fibroblasts were positioned adjacent to CD31 endothelial cells and infiltrating MPO^+^ neutrophils, suggesting that these fibroblasts occupy specialized perivascular niches that may facilitate neutrophil recruitment, adhesion, and persistence within the inflamed synovium (Fig. **S1**). Consistent with the imaging findings, quantitative analysis confirmed significantly increased *C3* expression in RA compared with OA FLS (Fig. **1D**). Furthermore, significantly elevated C3a concentrations were detected by ELISA in RA synovial fluid (Fig. **1E**) and in conditioned media collected from RA FLS cultures (Fig. **1F**). This difference was locally restricted, as C3a concentration in EDTA plasma samples were comparable between OA and RA patients (Fig. **S2A**). Paired analyses further confirmed this localized enrichment, showing significantly higher C3a concentrations in RA synovial fluid compared with plasma samples (Fig. **S2B, C**). We further demonstrated that intracellular C3/C3a predominantly localized to lysosomes in RA FLS, stained with lysotracker, whereas only limited colocalization with mitochondria was observed (Fig. **S2D**). Notably, pharmacological inhibition of complement factor B (CFBi) or factor D (CFDi) reduced intracellular C3/C3a protein expression in RA FLS (Fig. **S2D, E**). These findings suggest that alternative pathway activity is likely to contribute to C3 activation and generation of C3a in RA FLS.

We also observed that RA FLS expressed significantly higher levels of *CFB* and *CFD* compared with OA FLS (Fig. **S3A, B**). To determine whether the RA synovial environment upregulates complement expression, control FLS were stimulated with SF from patients with either OA or RA. Exposure to RA SF induced significantly higher expression of *C3*, *CFB*, and *CFD* compared with OA SF (Fig. **S3C–E**), indicating that the RA synovial milieu promotes the elevated expression of complement alternative pathway (AP) components in FLS. Moreover, TNFα and IFNα, which are implicated in the pathogenesis of RA, induced *in vitro* the expression of *C3*, *CFB*, and *CFD* in control FLS (Fig. **S3F-H**), demonstrating that RA-relevant inflammatory signals drive the upregulated expression of AP components in synovial fibroblasts likely contributing to enhanced complement AP activity.

We next investigated whether C3 expression defines a distinct fibroblast population by analyzing published single-cell RNA-sequencing datasets of synovial fibroblasts. t-SNE visualization demonstrated enrichment of *C3*-expressing fibroblasts in RA compared with OA synovium (Fig. **1G****, Supplementary Table 1**). Pathway enrichment analysis of differentially expressed genes revealed that *C3^+^* FLS were characterized by an inflammatory transcriptional program, with significant enrichment of pathways related to rheumatoid arthritis, complement and coagulation cascades, cell adhesion molecules, JAK-STAT signaling, TNF signaling, and NF-κB signaling (Fig. **1H**). Conversely, *C3^−^* FLS displayed enrichment of pathways associated with focal adhesion, extracellular matrix organization, regulation of the actin cytoskeleton, and cellular metabolic processes (Fig. **1H**).

Regarding the expression of specific genes of the complement and coagulation cascades pathway, *C3^+^* fibroblasts exhibited increased expression of several complement-associated genes, including *CFD* and *CFH* (Fig. **1I****, supplementary table 2**), whereas regarding the cell adhesion molecules pathway, *C3*^+^ fibroblasts displayed among others higher *ICAM1* (intercellular adhesion molecule-1) expression (Fig. **1J****, supplementary table 2**). Together, these findings identify *C3^+^* RA FLS as a distinct inflammatory fibroblast population enriched in complement- and adhesion-related signaling pathways, supporting a potential role for cell-intrinsic complement in shaping pathogenic fibroblast functions.

Since *ICAM1* was identified as one of the most prominently upregulated targets in *C3*^+^ fibroblasts, we next investigated the expression of adhesion molecules in RA FLS. *ICAM1* and *VCAM1* levels were significantly increased in RA compared with OA FLS (Fig. **S4A, B**). Consistent with these findings, immunofluorescence analysis demonstrated increased ICAM1 and VCAM1 protein expression in RA FLS compared with OA FLS (Fig. **S4C–F**). Moreover, treatment of control FLS with RA SF increased *ICAM1* and *VCAM1* expression compared with OA SF (Fig. **S4G, H**), suggesting that inflammatory factors within the RA synovial microenvironment contribute to the upregulation of adhesion molecules in FLS.

We then investigated whether complement signaling regulates ICAM1 expression. We initially observed enhanced ICAM1 protein expression in RA FLS treated with scrambled control peptide, whereas pharmacological inhibition of C3 activation with Cp40 markedly reduced ICAM1 staining (Fig. **2A**). Quantitative analysis of ICAM1 mean fluorescence intensity (MFI) confirmed a significant reduction following Cp40 treatment (Fig. **2B**). Consistent with these findings, *ICAM1* expression was also significantly decreased in Cp40-treated RA FLS (Fig. **2C**). Moreover, the selective inhibitors of complement factor B (CFBi, Iptacopan) or complement factor D (CFDi, Danicopan) reduced ICAM1 protein expression, as demonstrated by immunofluorescence microscopy (Fig. **2D, E**). Similarly, both CFBi and CFDi significantly reduced *ICAM1* expression (Fig. **2F**). Finally, to determine whether C3a is sufficient to induce ICAM1 expression, control FLS were stimulated with purified natural human C3a. C3a stimulation significantly increased *ICAM1* expression compared with vehicle-treated cells (Fig. **2G**).

**Figure 2.**
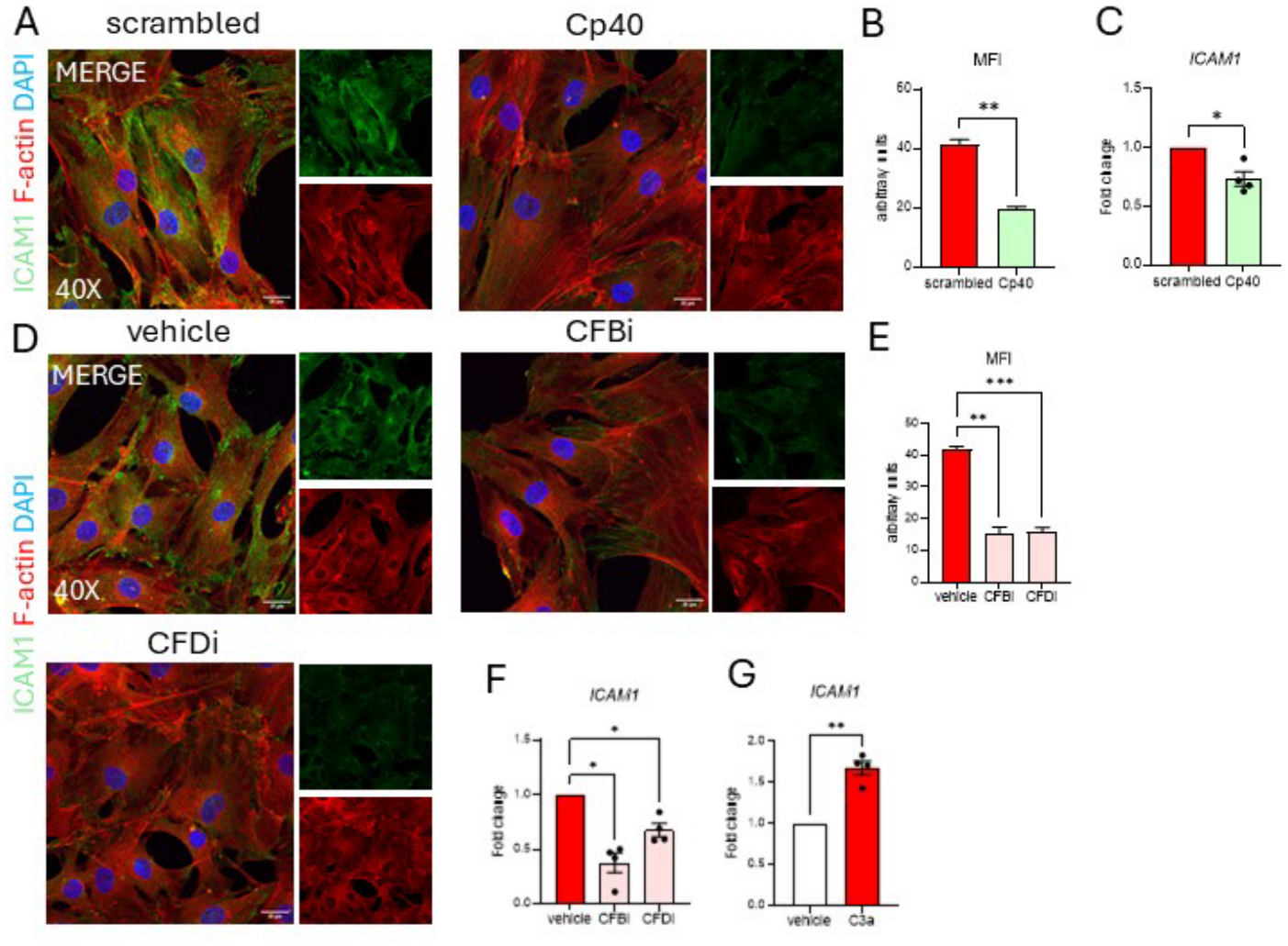
Treatment of RA FLS with C3 and AP-targeted inhibitors regulates ICAM1 expression. (**A**) Representative confocal immunofluorescence images of RA FLS treated with scrambled control peptide or the C3 inhibitor Cp40 and stained for ICAM1 (green), F-actin (red), and nuclei (blue). Images were acquired at 40× magnification and are representative of one of three independent experiments (n = 3); scale bar: 20 μm. (**B**) Quantification of ICAM1 MFI from the images shown in (A). **(C)** ICAM1 mRNA expression in RA FLS treated with scrambled control peptide or Cp40, expressed as fold change relative to the scrambled control group. **(D)** Representative confocal immunofluorescence images of RA FLS treated with vehicle control, complement factor B inhibitor (CFBi), or complement factor D inhibitor (CFDi) and stained for ICAM1 (green), F-actin (red), and nuclei (blue). Images were acquired at 40× magnification and are representative of one of three independent experiments (n = 3); scale bar: 20 μm. (**E**) Quantification of ICAM1 MFI from the images shown in (D). **(F)** ICAM1 mRNA expression in RA FLS treated with vehicle control, CFBi, or CFDi, expressed as fold change relative to the vehicle control group. **(G)** ICAM1 mRNA expression in control FLS stimulated with recombinant C3a, expressed as fold change relative to the vehicle control group. Data are presented as mean ± SEM. Panel B was analyzed using a paired two-tailed Student’s t-test. Panels C and G were analyzed using an unpaired two-tailed Mann-Whitney U test. Panels E and F were analyzed using repeated-measures one-way ANOVA followed by multiple-comparisons correction. *p < 0.05, **p < 0.01, ***p < 0.001.

### Cell-to-cell contact with RA FLS promotes neutrophil activation

Since ICAM1 mediates β2-integrin—dependent neutrophil adhesion to endothelial cells (16,17), we sought to investigate whether it can promote neutrophil interactions with FLS. Time-course analysis demonstrated a progressive increase in neutrophil adhesion and spreading during co-culture with RA FLS, with maximal changes in morphology observed after 150 min, as documented by increased neutrophil area and perimeter (Fig. **S5A-C**).

Neutrophils cultured with RA FLS exhibited increased spreading and changes in morphology compared to cells adhering to OA FLS (Fig. **3A-C**). To determine whether these morphological changes were associated with neutrophil activation, we assessed NET release in cell culture supernatants of neutrophils co-cultured with RA FLS or OA FLS. We observed significantly higher levels of CitH3 (Fig. **3D**) and extracellular DNA, quantified by Sytox Green fluorescence, in culture supernatants from RA FLS-neutrophil co-cultures compared to OA controls (Fig. **3E**). Similarly, RA FLS also promoted significantly higher production of H_2_O_2_, indicating enhanced oxidative burst activity (Fig. **3F**).

**Figure 3.**
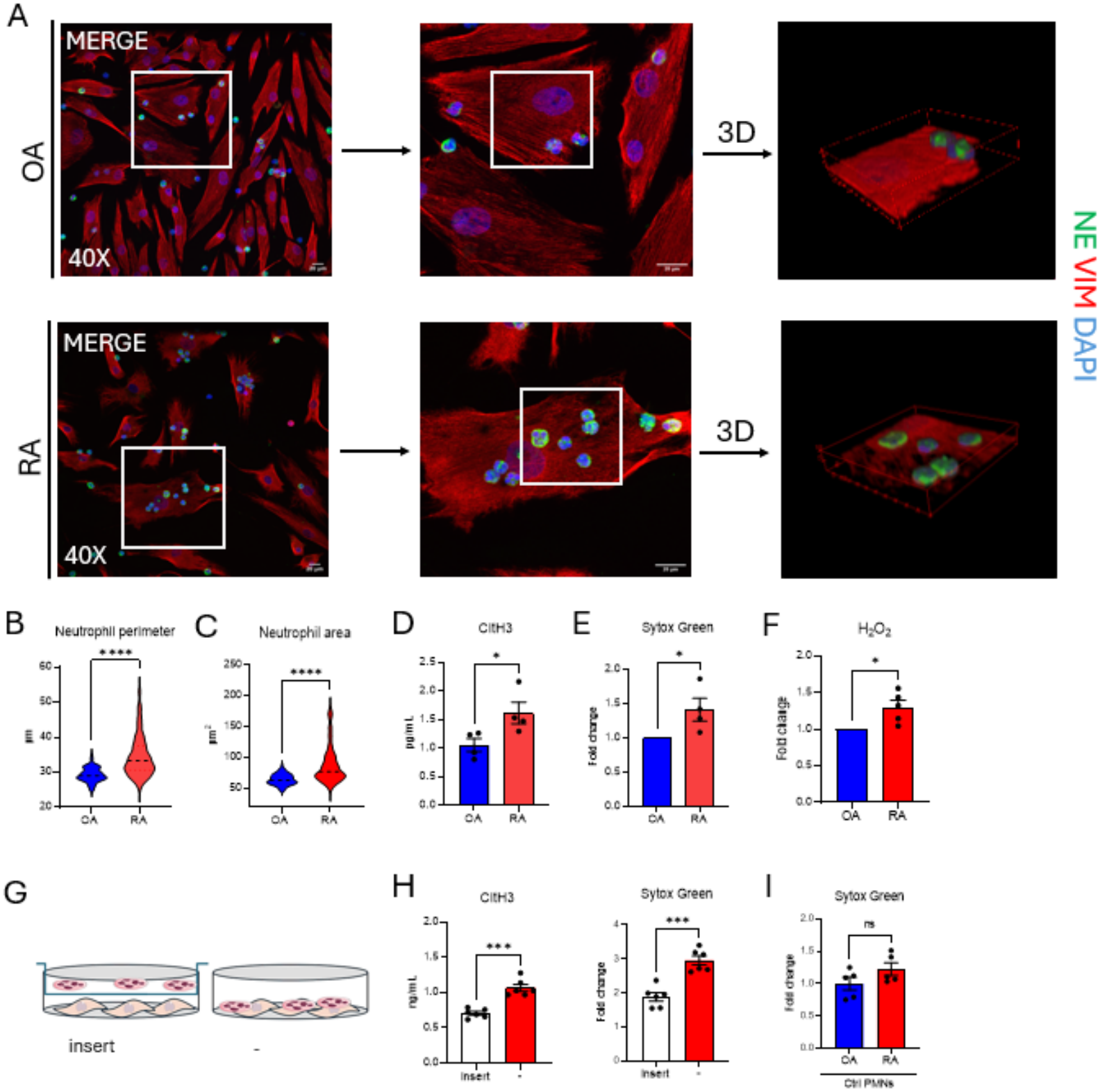
Direct neutrophil-RA FLS interaction amplifies neutrophil activation and promotes NET formation. (**A**) Representative confocal immunofluorescence images of control donor polymorphonuclear neutrophils (PMNs) co-cultured with OA or RA FLS. Images were acquired at 40× magnification, followed by high-resolution imaging (1024 × 1024 pixels) and three-dimensional (3D) reconstruction to visualize neutrophil-FLS interactions. Neutrophils were stained for neutrophil elastase (NE, green), fibroblasts for vimentin (VIM, red), and nuclei with DAPI (blue). Images are representative of one of three independent experiments (n = 3). Scale bar: 20 μm. (**B, C**) Quantification of neutrophil perimeter (B) and cell area (C) following co-culture with OA or RA FLS. (**D**) Citrullinated histone H3 (CitH3) concentrations measured by ELISA in supernatants collected from control PMNs following co-culture with OA or RA FLS. (**E**) Extracellular DNA release quantified by Sytox Green fluorescence in control PMNs following co-culture with OA or RA FLS, expressed as fold change relative to OA FLS co-culture. (**F**) ROS production measured as H O release in PMNs following co-culture with OA or RA FLS, expressed as fold change relative to OA FLS co-culture. (**G**) Schematic representation of direct and transwell (contact-independent) co-culture systems used to assess the requirement for cell-cell contact. **(H)** Corresponding CitH3 concentrations and Sytox Green fluorescence were measured in culture supernatants and expressed relative to PMNs cultured separated by the insert (n = 6). (**I**) Extracellular DNA release in control PMNs stimulated with conditioned media collected from OA or RA FLS cultures (n = 5). Data presented as mean ± SEM. Panels B, D-F, and Ι were analyzed using unpaired two-tailed Student’s t-tests. Panel C was analyzed using an unpaired two-tailed Mann-Whitney U test. Panel Η was analyzed using a paired two-tailed Student’s t-test. *p < 0.05, ***p < 0.001, **** p < 0.0001.

To address whether direct cell-to-cell contact is required for neutrophil activation by RA FLS, neutrophils were co-cultured with RA FLS either in direct contact or separated by a 0.4-μm transwell insert, preventing cell-to-cell contact. Both CitH3 release and extracellular DNA release were reduced when inserts were used (Fig. **3G****-**Η), demonstrating that NET induction depends on direct cell-to-cell contact. Consistent with this finding, cell culture supernatants from RA FLS failed to reproduce the enhanced extracellular DNA release observed during direct co-culture when compared to OA FLS (Fig. **3I**), indicating that soluble fibroblast-derived factors alone are insufficient to activate neutrophils in the absence of direct contact. Collectively, these findings demonstrate that RA FLS promote neutrophil adhesion, spreading, oxidative burst, and NET formation through a contact-dependent mechanism.

We further investigated the contribution of ICAM1 to RA FLS-mediated neutrophil activation. Treatment with a blocking anti-ICAM1 antibody prior to co-culture of RA FLS with neutrophils markedly reduced neutrophil adhesion and spreading compared with the isotype control, while inhibition of Vascular Adhesion Molecule-1 (VCAM1) had no effect (Fig. **4A-D**). Additionally, the level of CitH3 and extracellular DNA release, quantified by Sytox Green, in co-culture supernatants were significantly reduced in the presence of anti–ICAM1 antibody compared to isotype control (Fig. **4E, F**).

**Figure 4.**
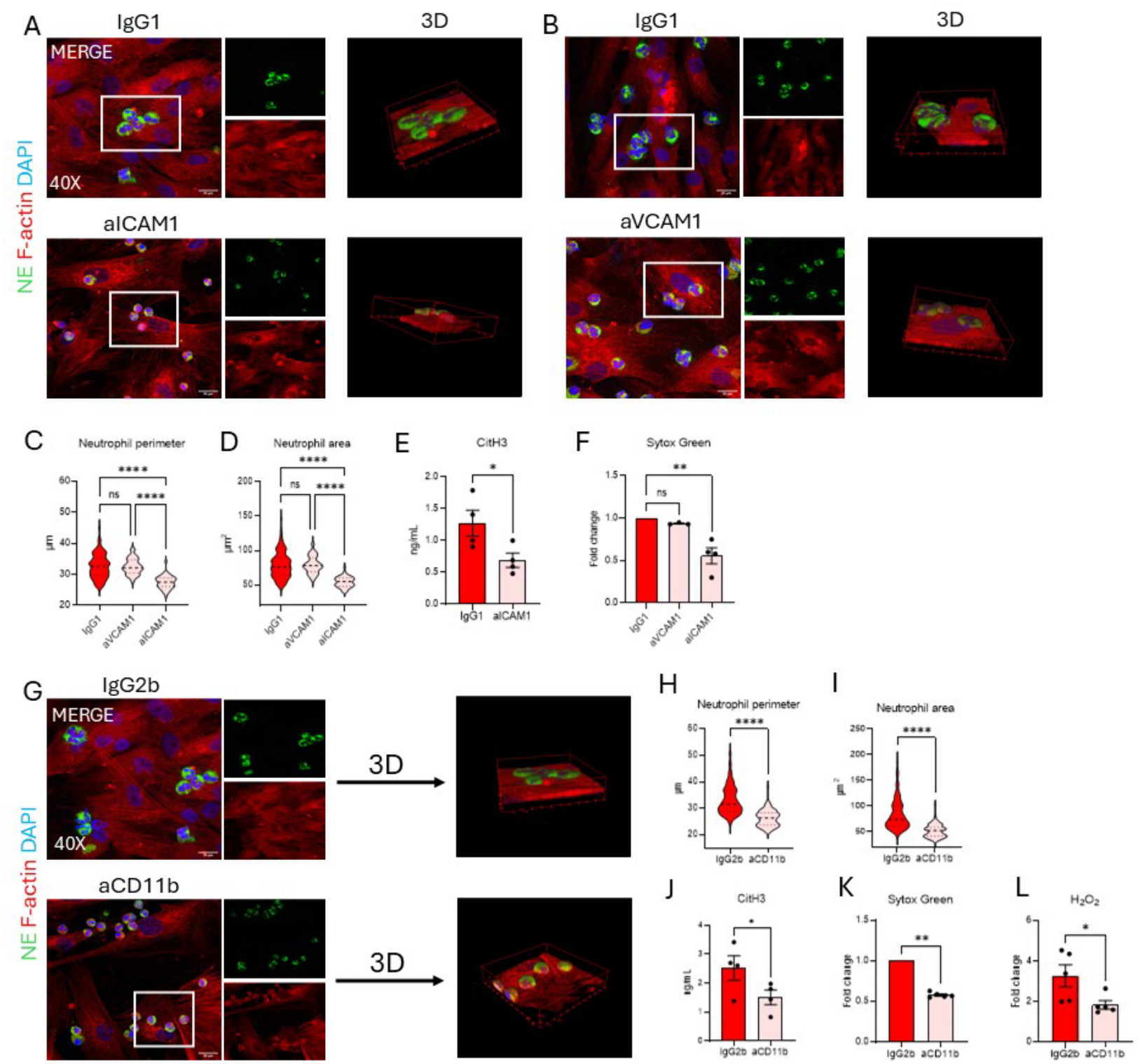
Integrin-mediated neutrophil activation by RA fibroblasts requires ICAM1 and CD11b. (**A, B**) Representative confocal images of control PMNs co-cultured with RA FLS pre-treated with IgG1, anti-ICAM1 (aICAM1), or anti-VCAM1 (aVCAM1). Neutrophils are labeled with neutrophil elastase (NE, green), FLS with F-actin (red), and nuclei with DAPI (blue). White boxes indicate regions selected for three-dimensional (3D) reconstruction. Images are representative of three independent experiments; scale bar: 20 μm. (**C, D**) Quantification of neutrophil perimeter (C) and cell area (D) following co-culture with RA FLS under IgG1, aICAM1, or aVCAM1 conditions. (**E**) Levels of CitH3 in supernatants from PMNs co-cultured with RA FLS in the presence of IgG1 or aICAM1. (**F**) Extracellular DNA released by PMNs co-cultured with RA FLS under IgG1, aVCAM1, or aICAM1 conditions, expressed as fold change relative to the IgG1 control. (**G**) Representative confocal images of control PMNs pre-incubated with an IgG2b isotype control or anti-CD11b antibody (aCD11b) and subsequently co-cultured with RA FLS. Neutrophils are labeled with neutrophil elastase (NE, green), F-actin is shown in red, and nuclei (DAPI) in blue. Images were acquired at 40× magnification, with three-dimensional (3D) reconstructions demonstrating neutrophil–FLS interactions. Images are representative of three independent experiments; scale bar: 20 μm. (**H, I**) Quantification of neutrophil perimeter (H) and cell area (I) following co-culture with RA FLS under IgG2b or aCD11b conditions. (**J**) Levels of CitH3 and (**K**) extracellular DNA. DNA levels expressed as fold change relative to the IgG2b control. (**L**) ROS production in PMNs following co-culture with RA FLS, expressed as fold change relative to IgG2b-treated PMNs. Images are representative of three independent experiments. Data are presented as mean ± SEM. Statistical analyses were performed using one-way ANOVA for panel C; Kruskal–Wallis test followed by multiple-comparisons testing for panels D and F; paired two-tailed Student’s t-test for panels E and K; and unpaired two-tailed Mann–Whitney U test for panels H, I, J, and L. *p < 0.05, **p < 0.01, ****p < 0.0001.

Given that ICAM-1 is a canonical ligand for the β2 integrin Mac-1 (αΜβ2, CD11b/CD18), we next demonstrated that blockade of the CD11b subunit significantly impaired neutrophil adhesion and spreading on RA FLS (Fig. **4G-I**), CitH3 release (Fig. **4J**), extracellular DNA release (Fig. **4K**), and neutrophil-derived H O production (Fig. **4L**). Together, these findings identify ICAM1–Mac-1 interactions as a critical axis linking RA FLS adhesion to neutrophil activation and NET formation.

### C3 activation promotes RA FLS–neutrophil interactions and NET formation

Since ICAM1 mediates neutrophil activation by RA FLS and our findings demonstrated that complement regulates ICAM1 expression, we next investigated whether C3 inhibition could attenuate RA FLS-induced neutrophil activation. RA FLS were treated with the C3 inhibitor Cp40 prior to co-culture with neutrophils. Cp40 treatment markedly reduced neutrophil adhesion and spreading compared with the scrambled control peptide (Fig. **5A**), as confirmed by significant reductions in neutrophil perimeter and cell area (Fig. **5B, C**). Consistent with these findings, CitH3 levels and extracellular DNA release were significantly reduced following Cp40 treatment (Fig. **5D, E**). Cp40 treatment also decreased neutrophil-derived H O production (Fig. **5F**). Together, these findings demonstrate that C3 inhibition with Cp40 (Fig. **S6A**) contributes to RA FLS-induced neutrophil adhesion, and activation, further supporting a functional link between complement activation and the ICAM1–Mac-1-dependent interactions identified above.

**Figure 5.**
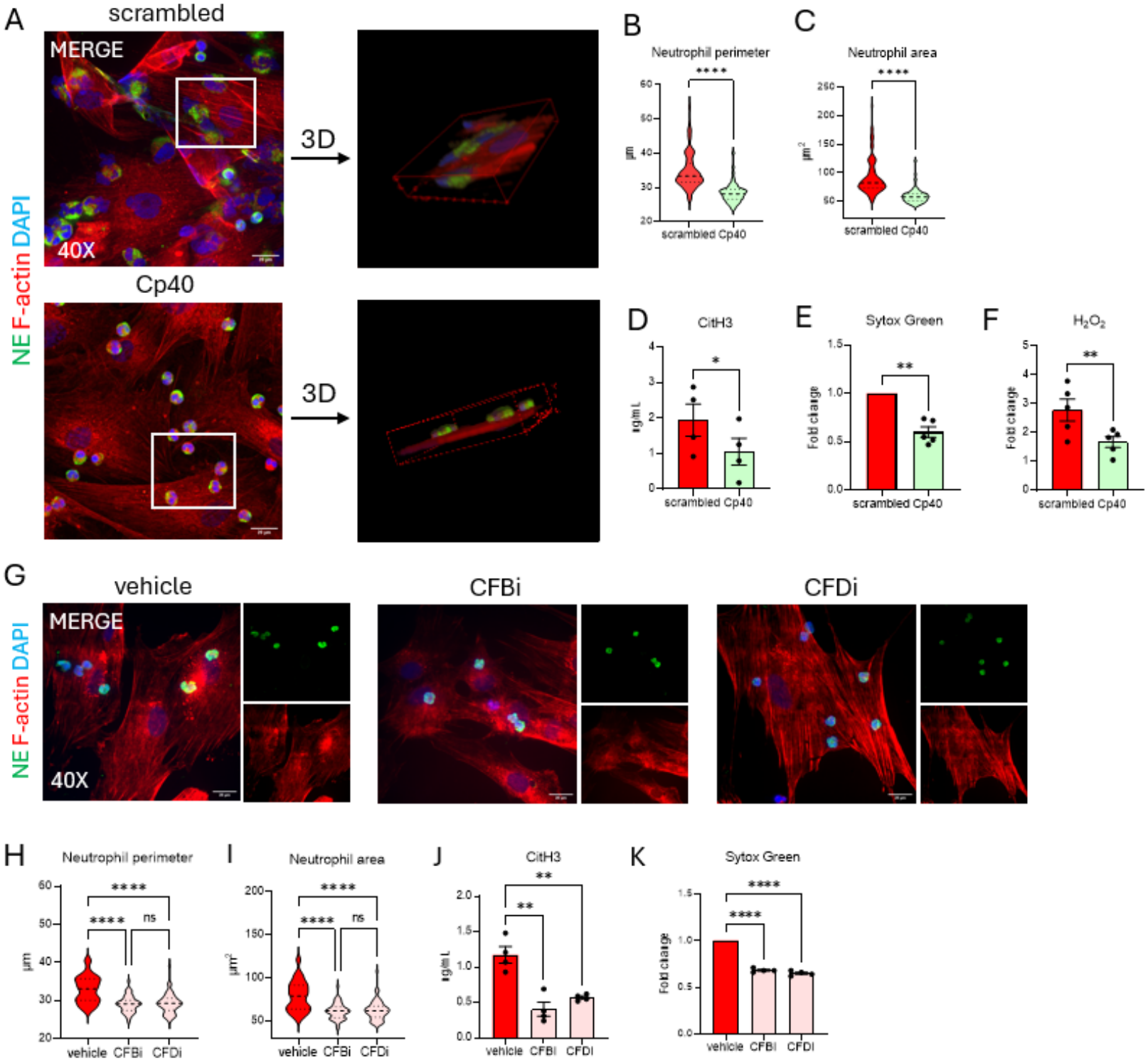
Complement C3 activation promotes RA FLS-induced neutrophil activation and adhesion. **(A)** Representative confocal images of control PMNs co-cultured with RA FLS treated with a scrambled control peptide or the C3 inhibitor Cp40. Neutrophils are labeled with neutrophil elastase (NE, green), F-actin is shown in red, and nuclei in blue (DAPI). Images were acquired at 40× magnification, with 3D reconstructions demonstrating neutrophil–FLS interactions and are representative of three independent experiments; scale bar: 20 μm. **(B–C)** Quantification of neutrophil perimeter (B) and cell area (C) following co-culture with scrambled peptide– or Cp40-treated RA FLS. **(D)** Levels of CitH3 in supernatants collected from PMNs co-cultured with scrambled peptide– or Cp40-treated RA FLS. **(E)** Extracellular DNA levels expressed as fold change relative to the scrambled peptide control and **(F)** ROS production by PMNs. (**G**) Representative confocal immunofluorescence images of neutrophils co-cultured with RA FLS treated with vehicle, a complement factor B inhibitor (CFBi), or a complement factor D inhibitor (CFDi). Neutrophils are stained for neutrophil elastase (NE, green), F-actin is shown in red, and nuclei in blue (DAPI). Images were acquired at 40× magnification and are representative of three independent experiments; scale bar: 20 μm. (**H, I**) Quantification of neutrophil perimeter and cell area following co-culture with RA FLS under the indicated conditions. **(J)** CitH3 levels (pg/mL) in co-culture supernatants and **(K)** extracellular DNA levels. Panels B and C were analyzed using paired non-parametric tests; panels D–F using paired t-tests; panels H-K using repeated-measures one-way ANOVA with multiple-comparisons correction. Data are presented as mean ± SEM. *p < 0.05, **p < 0.01, ****p < 0.0001.

We next investigated whether selective inhibition of the alternative complement pathway could similarly attenuate this phenomenon. To this end, treatment of RA FLS with Iptacopan, a complement factor B inhibitor (CFBi), or Danicopan, a complement factor D inhibitor (CFDi), prior to co-culture with neutrophils significantly reduced neutrophil adhesion and spreading (Fig. **5G–I**), CitH3 levels and extracellular DNA release (Fig. **5J, K**), compared with vehicle-treated controls. These findings indicate that inhibition of alternative pathway activity (**Fig. S6B**) contributes to RA FLS-induced neutrophil activation and NET formation.

### C3 inhibition reduces secretion of extracellular matrix proteins that support leukocyte adhesion

To further characterize the role of C3 inhibition on the RA FLS secretome, RA FLS were treated with either scrambled control peptide or the C3 inhibitor Cp40 under serum-free conditions. Cell-free supernatants were subsequently collected and subjected to mass spectrometry-based proteomic analysis to profile proteins secreted by FLS. Differential secretion analysis and subsequent Gene Ontology (GO) enrichment analysis and Reactome pathway analysis demonstrated Cp40 significantly downregulated the expression of proteins predominantly associated with extracellular matrix (ECM), including ECM structural components, proteoglycans, organization, binding, degradation, as well as integrin binding, integrin cell surface interactions, collagen binding and laminin interactions (Fig. **6A, B**). We further validated the proteomic findings, showing reduced fibronectin (FN1) and laminin subunit alpha-4 (LAMA4) expression in RA FLS treated with Cp40 compared with scrambled control (Fig. **6C**).

**Figure 6.**
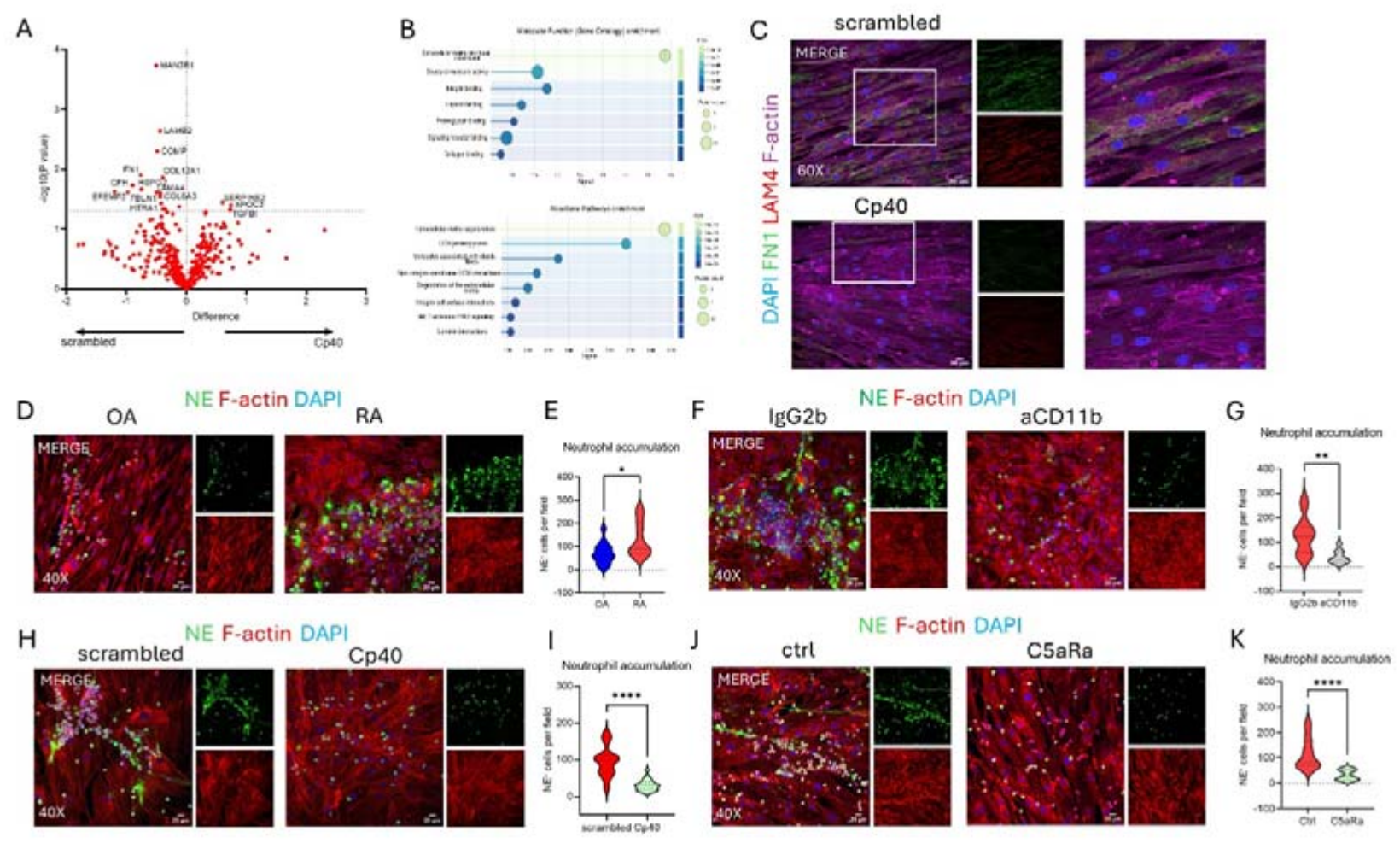
Complement C3 inhibition alters the RA FLS secretome and reduces extracellular matrix components involved in leukocyte adhesion and accumulation. **(A)** Volcano plot showing differentially secreted proteins of RA FLS treated with scrambled control peptide or Cp40 (n = 4). Selected differentially expressed proteins are annotated. The dashed horizontal line indicates the statistical significance threshold. **(B)** Gene Ontology (GO; Molecular Function) and Reactome pathway enrichment analyses of differentially secreted proteins. Dot size represents the number of proteins assigned to each pathway, whereas dot color indicates the false discovery rate (FDR). **(C)** Representative images of RA FLS treated with scrambled peptide or Cp40 and stained for FN1 (green), LAMA4 (red), F-actin (magenta), and nuclei (DAPI, blue). Higher-magnification views are presented on the right. Images were acquired at 60× magnification and are representative of one of three independent experiments (n = 3). Scale bar: 20 μm. **(D)** Representative images of OA and RA FLS cultured in a 3D hydrogel matrix followed by the addition of neutrophils. Cells were stained for neutrophil elastase (NE, green), F-actin (red), and nuclei (DAPI, blue). Images were acquired at 40× magnification and are representative of one of two independent experiments (n = 2). Scale bar: 20 μm. **(E)** Quantification of neutrophil accumulation within the 3D matrices shown in (D). Data are presented as violin plots with 12 independent fields analyzed per condition. **(F)** Representative images of RA FLS cultured in a 3D hydrogel matrix and co-cultured with neutrophils in the presence of an IgG2b isotype control antibody or an anti-CD11b antibody (aCD11b). Cells were stained for NE (green), F-actin (red), and nuclei (DAPI, blue). Images were acquired at 40× magnification and are representative of one of two independent experiments (n = 2). Scale bar: 20 µm. **(G)** Quantification of neutrophil accumulation within the 3D matrices shown in (F). Data are presented as violin plots with 9-11 independent fields analyzed per condition. **(H)** Representative images of RA FLS cultured in a 3D hydrogel matrix, pre-treated with scrambled control peptide or Cp40, followed by the addition of neutrophils. Cells were stained for NE (green), F-actin (red), and nuclei (DAPI, blue). Images were acquired at 40× magnification and are representative of one of two independent experiments (n = 2). Scale bar: 20 μm. **(I)** Quantification of neutrophil accumulation within the 3D hydrogel cultures shown in (H). Data are presented as violin plots with 15-16 independent fields analyzed per condition. **(J)** Representative confocal immunofluorescence images of RA FLS cultured in a 3D hydrogel matrix and co-cultured with neutrophils in the presence of vehicle control or the C5a receptor antagonist (C5aRa). Cells were stained for NE (green), F-actin (red), and nuclei (DAPI, blue). Images were acquired at 40× magnification and are representative of one of two independent experiments (n = 2). Scale bar: 20 μm. **(K)** Quantification of neutrophil accumulation within the 3D hydrogel cultures shown in (J). Data are presented as violin plots with 15-16 independent fields analyzed per condition. Panel E was analyzed using the Mann-Whitney U test; panels G, I and K were analyzed using unpaired Student’s t-tests. Data are presented as mean ± SEM. Statistical significance is indicated as *p < 0.05, **p < 0.01, ****p < 0.0001.

To study whether complement-dependent alterations in fibroblast-derived ECM proteins can alter neutrophil infiltration and activation, we established a three-dimensional (3D) cell culture system using FLS from patients with OA or RA. We observed that neutrophil infiltration within RA FLS-containing matrices was increased compared to OA FLS-containing matrices (Fig. **6D, E**). In addition, neutrophils within RA matrices showed increased NET formation (Figure **6D**).

To determine whether neutrophil accumulation within the RA fibroblast-derived matrix depends on integrin-mediated adhesive interactions, neutrophils were pretreated with a blocking antibody against CD11b. CD11b blockade significantly reduced neutrophil accumulation within the fibroblast-containing matrix compared to IgG2b-treated controls (Fig. **6F, G**). Given the prominent role of complement signaling in regulating the RA FLS secretome, we next investigated whether C3 inhibition could alter neutrophil-fibroblast interactions within this 3D microenvironment. To this end, RA FLS embedded within the hydrogel matrix were cultured in the presence of control peptide or the C3 inhibitor Cp40 prior to neutrophil addition, with treatments initiated on day 2 after FLS seeding and repeated every 2 days until neutrophil addition, which occurred approximately 10 days after seeding. Immunofluorescence analysis revealed a marked reduction in neutrophil accumulation and activation within Cp40-treated matrices compared to controls (Fig. **6H, I**).

While the above findings indicate that complement-dependent ECM remodeling and integrin-mediated adhesion contribute to neutrophil accumulation within the RA fibroblast matrix, complement activation may also promote neutrophil recruitment through the generation of the potent chemoattractant C5a. We therefore examined whether C5a receptor signaling contributes to neutrophil accumulation within the fibroblast-derived matrix. Pharmacological inhibition of C5aR in neutrophils significantly reduced neutrophil accumulation in RA FLS-containing hydrogels compared to vehicle-treated cells (Fig. **6J, K**). Using transwell chemotaxis assays, we demonstrated increased neutrophil migration towards RA synovial fluid compared to OA synovial fluid (Fig. **S7A**), an effect that was significantly reduced by C5aR blockade (Fig. **S7B**). Together, these findings suggest that complement may promote neutrophil accumulation within the RA synovial microenvironment through complementary mechanisms involving C3-dependent modulation of the adhesive ECM and C5a-mediated neutrophil recruitment.

### Cell-to-cell contact and NET formation sustain complement activation during RA FLS–neutrophil interactions

Since NETs can activate complement (18,19), we next investigated whether NET formation contributes to complement activation during RA FLS–neutrophil interactions. To assess local complement activation, C3a levels were quantified in RA FLS-neutrophil co-culture supernatants. We assessed whether direct cell-to-cell contact contributes to this process. C3a levels were reduced in cell culture supernatants when transwell inserts were used compared with direct co-culture, indicating that physical interactions between FLS and neutrophils enhance local C3 processing (Fig. **S8A**). Consistent with this contact-dependent mechanism, ICAM1 blockade also significantly reduced C3a levels (Fig. **S8B**). Given the capacity of NETs to promote complement activation, we then examined whether NET formation contributes to C3a generation in this setting. Treatment with DNase I or the pan-PAD inhibitor Cl-amidine significantly reduced extracellular DNA release, as assessed by Sytox Green (Fig. **S8C**). Importantly, both DNase I and Cl-amidine also significantly reduced C3a levels in RA FLS–PMN co-culture supernatants (Fig. **S8D**), suggesting that NETs contribute to local complement activation during FLS–neutrophil interactions.

To further investigate the relationship between NETs and complement in RA, we performed proteomic analysis of NET-associated proteins isolated from neutrophils treated with RA synovial fluid. Reactome pathway enrichment analysis revealed significant enrichment of the complement cascade and regulation of the complement cascade among NET-associated proteins (Fig. **S8E**). Several components of the complement cascade, including C3, C5, CFB, CFI, components of the C1 complex, and MASP proteins, were detected (Fig. **S8F**). These findings demonstrate that NET structures can interact with complement proteins within RA synovial fluid.

We also examined the spatial distribution of C3/C3a in the RA synovium. Confocal immunofluorescence of RA synovial tissue demonstrated C3/C3a staining throughout the inflamed synovium, including areas near NE-positive infiltrating neutrophils and vimentin-positive cells (Fig. **S8G**).

## Discussion

RA is increasingly recognized as a disease sustained by reciprocal interactions between immune and stromal cells. Here, we show for the first time that RA FLS act as inflammatory cells capable of directly activating neutrophils and that complement is a key regulator of this interaction. RA FLS promoted neutrophil adhesion, spreading, oxidative burst, and NET formation through direct cell-to-cell contact, mainly mediated by the ICAM1–Mac-1 axis. Importantly, complement activation shaped this pro-adhesive fibroblast phenotype, while FLS–neutrophil interaction and NET formation further enhanced complement activation. Together, our findings support a feed-forward FLS–complement–neutrophil circuit that may sustain inflammation within the rheumatoid synovium.

Complement activation in RA has been considered mainly in the context of circulating complement proteins and their activation within SF (10,20,21). However, increasing evidence suggests that resident stromal cells may also contribute to local complement production. RA FLS have been previously shown to express complement components, including C3 (9). Herein, we identified a subpopulation of *C3*^+^ FLS characterized by inflammatory and cell adhesion signatures. These findings extend previous studies describing functional fibroblast heterogeneity in RA (22–24) and suggest that C3 expression is associated with an inflammatory FLS phenotype with an increased capacity to interact with immune cells.

In this study, we show that neutrophil adhesion on RA FLS, mediated via Mac-1-dependent interaction with ICAM1, induces neutrophil activation and NET release. Even though the role of neutrophils and NETs in the activation of FLS in RA has been extensively studied (25–27), this is the first study showing that FLS are able to enhance local inflammation through direct activation of immune cells. Recent studies unveil the previously unrecognized plasticity of neutrophils (28). Interestingly, vascular pericytes have been reported to modulate the pattern-recognition capabilities, and motility dynamics of myeloid leukocytes through physical interaction and secretion of chemotactic factors (29). Our findings provide evidence for the role of FLS within RA synovium in the modulation of neutrophil function, which in turn fuels local inflammation.

We further demonstrated that complement activation appears to regulate this adhesive fibroblast-neutrophil interaction. Inhibition of C3, factor B, or factor D reduced ICAM1 expression in RA FLS, whereas C3a stimulation increased ICAM1 expression. Complement inhibition also reduced neutrophil adhesion and NET formation. These findings suggest that complement changes the phenotype of RA FLS, increasing their capacity to interact and activate neutrophils. Complement, therefore, provides a mechanistic link between fibroblast activation and neutrophil effector responses. This effect extended beyond ICAM1. C3 inhibition altered the RA FLS secretome and reduced ECM proteins involved in integrin-mediated interactions, including fibronectin-1 and laminin subunits LAMA4 and LAMB2 (30,31). Complement may, therefore, shape both the cell surface and extracellular environment of RA FLS, creating a niche that supports neutrophil accumulation and activation. Using co-culture systems and proteomic analysis of NET-associated proteins derived from neutrophils cultured with synovial fluid from patients with RA, we demonstrate that NETs may act as scaffolds for amplification of complement responses in RA synovium and synovial fluid. In this regard, we identified several complement components among NET proteins, consistent with previous evidence linking NETs with complement activation (19,32).

In conclusion, our findings uncover a novel, pathogenic feed-forward circuit within the rheumatoid synovium driven by the bidirectional interplay among inflammatory FLS, complement activation, and neutrophils. By demonstrating that complement-primed FLS directly promote neutrophil adhesion and NET release, which in turn may fuel further local complement activation, we highlight the role of FLS as active orchestrators of innate immune responses. Interruption of this FLS–complement–neutrophil axis by targeting local complement components or specific adhesive interactions, may represent a potential therapeutic strategy to dismantle the self-sustaining inflammatory niche in rheumatoid arthritis.

## Data Availability

All data produced in the present study are available upon reasonable request to the authors.

## References

1. Bartok B, Firestein GS. Fibroblast-like synoviocytes: key effector cells in rheumatoid arthritis. Immunol Rev. 2010 Jan;233(1):233–55. doi:10.1111/j.0105-2896.2009.00859.x PubMed PMID: 20193003; PubMed Central PMCID: PMC2913689.

2. Mizoguchi F, Slowikowski K, Wei K, Marshall JL, Rao DA, Chang SK, et al. Functionally distinct disease-associated fibroblast subsets in rheumatoid arthritis. Nat Commun. 2018 Feb 23;9(1):789. doi:10.1038/s41467-018-02892-y PubMed PMID: 29476097; PubMed Central PMCID: PMC5824882.

3. Ziyadullaev SK, Khudaiberdiev SS, Aripova TU, Chirumbolo S, Kamalov ZS, Bjørklund G, et al. Synovial Fluid as a Crucial Component of the Joint Microenvironment in Rheumatoid Arthritis. Immune Netw. 2025 Apr;25(2):e2. doi:10.4110/in.2025.25.e2 PubMed PMID: 40342839; PubMed Central PMCID: PMC12056296.

4. Chen W, Wang Q, Ke Y, Lin J. Neutrophil Function in an Inflammatory Milieu of Rheumatoid Arthritis. J Immunol Res. 2018;2018:8549329. doi:10.1155/2018/8549329 PubMed PMID: 30622982; PubMed Central PMCID: PMC6304923.

5. Iwamoto T, Okamoto H, Toyama Y, Momohara S. Molecular aspects of rheumatoid arthritis: chemokines in the joints of patients. FEBS J. 2008 Sep;275(18):4448–55. doi:10.1111/j.1742-4658.2008.06580.x PubMed PMID: 18662305.

6. Khandpur R, Carmona-Rivera C, Vivekanandan-Giri A, Gizinski A, Yalavarthi S, Knight JS, et al. NETs are a source of citrullinated autoantigens and stimulate inflammatory responses in rheumatoid arthritis. Sci Transl Med. 2013 Mar 27;5(178):178ra40. doi:10.1126/scitranslmed.3005580 PubMed PMID: 23536012; PubMed Central PMCID: PMC3727661.

7. Mastellos DC, Hajishengallis G, Lambris JD. A guide to complement biology, pathology and therapeutic opportunity. Nat Rev Immunol. 2024 Feb;24(2):118–41. doi:10.1038/s41577-023-00926-1 PubMed PMID: 37670180.

8. Grant EP, Picarella D, Burwell T, Delaney T, Croci A, Avitahl N, et al. Essential Role for the C5a Receptor in Regulating the Effector Phase of Synovial Infiltration and Joint Destruction in Experimental Arthritis. J Exp Med. 2002 Dec 2;196(11):1461–71. doi:10.1084/jem.20020205 PubMed PMID: 12461081; PubMed Central PMCID: PMC2194257.

9. Friščić J, Böttcher M, Reinwald C, Bruns H, Wirth B, Popp SJ, et al. The complement system drives local inflammatory tissue priming by metabolic reprogramming of synovial fibroblasts. Immunity. 2021 Dec 11;54(5):1002–1021.e10. doi:10.1016/j.immuni.2021.03.003 PubMed PMID: 33761330.

10. Brodeur JP, Ruddy S, Schwartz LB, Moxley G. Synovial fluid levels of complement SC5b-9 and fragment Bb are elevated in patients with rheumatoid arthritis. Arthritis Rheum. 1991 Dec;34(12):1531–7. doi:10.1002/art.1780341209 PubMed PMID: 1747138.

11. Moxley G, Ruddy S. Elevated C3 anaphylatoxin levels in synovial fluids from patients with rheumatoid arthritis. Arthritis Rheum. 1985 Oct;28(10):1089–95. doi:10.1002/art.1780281003 PubMed PMID: 3876836.

12. Mollnes TE, Paus A. Complement activation in synovial fluid and tissue from patients with juvenile rheumatoid arthritis. Arthritis Rheum. 1986 Nov;29(11):1359–64. doi:10.1002/art.1780291108 PubMed PMID: 3778542.

13. Harboe M, Mollnes TE. The alternative complement pathway revisited. J Cell Mol Med. 2008 Aug;12(4):1074–84. doi:10.1111/j.1582-4934.2008.00350.x PubMed PMID:18419792; PubMed Central PMCID: PMC3865650.

14. Holers VM. The evolving landscape of complement therapeutics in rheumatology. Annals of the Rheumatic Diseases. 2026 Jun 1;85(6):969–83. doi:10.1016/j.ard.2026.02.020 PubMed PMID: 42002469.

15. Qu H, Ricklin D, Bai H, Chen H, Reis ES, Maciejewski M, et al. New analogs of the clinical complement inhibitor compstatin with subnanomolar affinity and enhanced pharmacokinetic properties. Immunobiology. 2013 Apr 1;218(4):496–505. doi:10.1016/j.imbio.2012.06.003

16. Smith CW, Marlin SD, Rothlein R, Toman C, Anderson DC. Cooperative interactions of LFA-1 and Mac-1 with intercellular adhesion molecule-1 in facilitating adherence and transendothelial migration of human neutrophils in vitro. J Clin Invest. 1989 Jun;83(6):2008–17. doi:10.1172/JCI114111 PubMed PMID: 2566624; PubMed Central PMCID: PMC303925.

17. Lyck R, Enzmann G. The physiological roles of ICAM-1 and ICAM-2 in neutrophil migration into tissues. Curr Opin Hematol. 2015 Jan;22(1):53–9. doi:10.1097/MOH.0000000000000103 PubMed PMID: 25427141.

18. de Bont CM, Boelens WC, Pruijn GJM. NETosis, complement, and coagulation: a triangular relationship. Cell Mol Immunol. 2019 Jan;16(1):19–27. doi:10.1038/s41423-018-0024-0 PubMed PMID: 29572545; PubMed Central PMCID: PMC6318284.

19. Wang H, Wang C, Zhao MH, Chen M. Neutrophil extracellular traps can activate alternative complement pathways. Clin Exp Immunol. 2015 Sep;181(3):518–27. doi:10.1111/cei.12654 PubMed PMID: 25963026; PubMed Central PMCID: PMC4557387.

20. Ricklin D, Hajishengallis G, Yang K, Lambris JD. Complement: a key system for immune surveillance and homeostasis. Nat Immunol. 2010 Sep;11(9):785–97. doi:10.1038/ni.1923 PubMed PMID: 20720586; PubMed Central PMCID: PMC2924908.

21. Trouw LA, Pickering MC, Blom AM. The complement system as a potential therapeutic target in rheumatic disease. Nat Rev Rheumatol. 2017 Sep;13(9):538–47. doi:10.1038/nrrheum.2017.125 PubMed PMID: 28794515.

22. Mizoguchi F, Slowikowski K, Wei K, Marshall JL, Rao DA, Chang SK, et al. Functionally distinct disease-associated fibroblast subsets in rheumatoid arthritis. Nat Commun. 2018 Feb 23;9(1):789. doi:10.1038/s41467-018-02892-y PubMed PMID: 29476097; PubMed Central PMCID: PMC5824882.

23. Zhang F, Wei K, Slowikowski K, Fonseka CY, Rao DA, Kelly S, et al. Defining inflammatory cell states in rheumatoid arthritis joint synovial tissues by integrating single-cell transcriptomics and mass cytometry. Nat Immunol. 2019 Jul;20(7):928–42. doi:10.1038/s41590-019-0378-1 PubMed PMID: 31061532; PubMed Central PMCID: PMC6602051.

24. Croft AP, Campos J, Jansen K, Turner JD, Marshall J, Attar M, et al. Distinct fibroblast subsets drive inflammation and damage in arthritis. Nature. 2019 Jun;570(7760):246–51. doi:10.1038/s41586-019-1263-7 PubMed PMID: 31142839; PubMed Central PMCID: PMC6690841.

25. Carmona-Rivera C, Carlucci PM, Moore E, Lingampalli N, Uchtenhagen H, James E, et al. Synovial fibroblast-neutrophil interactions promote pathogenic adaptive immunity in rheumatoid arthritis. Sci Immunol. 2017 Apr;2(10):eaag3358. doi:10.1126/sciimmunol.aag3358 PubMed PMID: 28649674; PubMed Central PMCID: PMC5479641.

26. Papadimitriou E, Natsi AM, Tsironidou V, Eftalitsidis E, Linden M van der, Waaijenberg K, et al. Immunothrombosis promotes the interaction between neutrophils and synovial fibroblasts in rheumatoid arthritis. Translational Research. 2026 Sep 1;295:82–94. doi:10.1016/j.trsl.2026.06.009 PubMed PMID: 42276163.

27. Tang J, Xia J, Gao H, Jiang R, Xiao L, Sheng H, et al. IL33-induced neutrophil extracellular traps (NETs) mediate a positive feedback loop for synovial inflammation and NET amplification in rheumatoid arthritis. Exp Mol Med. 2024 Dec;56(12):2602–16. doi:10.1038/s12276-024-01351-7

28. He W, Yan L, Hu D, Hao J, Liou Y, Luo G. Neutrophil heterogeneity and plasticity: unveiling the multifaceted roles in health and disease. MedComm (2020). 2025 Jan 21;6(2):e70063. doi:10.1002/mco2.70063 PubMed PMID: 39845896; PubMed Central PMCID: PMC11751288.

29. Stark K, Eckart A, Haidari S, Tirniceriu A, Lorenz M, von Brühl ML, et al. Capillary and arteriolar pericytes attract innate leukocytes exiting through venules and “instruct” them with pattern-recognition and motility programs. Nat Immunol. 2013 Jan;14(1):41–51. doi:10.1038/ni.2477

30. MCP-1-stimulated monocyte attachment to laminin is mediated by beta 2-integrins | American Journal of Physiology-Cell Physiology | American Physiological Society. American Journal of Physiology-Cell Physiology [Internet]. [cited 2026 Oct 24]. Available from: https://journals.physiology.org/doi/10.1152/ajpcell.1994.267.4.C1112

31. Walzog B, Schuppan D, Heimpel C, Hafezi-Moghadam A, Gaehtgens P, Ley K. The leukocyte integrin Mac-1 (CD11b/CD18) contributes to binding of human granulocytes to collagen. Exp Cell Res. 1995 Dec;218(1):28–38. doi:10.1006/excr.1995.1127 PubMed PMID: 7737365.

32. Yuen J, Pluthero FG, Douda DN, Riedl M, Cherry A, Ulanova M, et al. NETosing Neutrophils Activate Complement Both on Their Own NETs and Bacteria via Alternative and Non-alternative Pathways. Front Immunol. 2016;7:137. doi:10.3389/fimmu.2016.00137 PubMed PMID: 27148258; PubMed Central PMCID: PMC4831636.

