## Supplementary Material for "Complement activation fuels synovial fibroblast-mediated neutrophil activation in rheumatoid arthritis"

#### Supplementary Materials and Methods

##### 1. Isolation of plasma EDTA (PE), synovial fluid (SF) and peripheral blood neutrophils

Venous blood samples from healthy donors and patients with RA or OA were collected using BD Vacutainer® $K_2$EDTA tubes (Becton, Dickinson and Company). After centrifugation at 500×g for 15 minutes, the plasma was separated and stored at -80°C for subsequent analyses.

Synovial fluid (SF) was collected from OA and RA patients through therapeutic joint aspiration under sterile conditions. Samples were immediately transported to the laboratory for processing. To remove cellular content and debris, SF was centrifuged at 500×g for 10 minutes at room temperature. The supernatant was aliquoted and stored at –80°C for later analysis.

Peripheral blood was collected in heparinized tubes, and neutrophils were isolated using a double-density Histopaque gradient (1.119 g/mL and 1.077 g/mL; Sigma-Aldrich, St. Louis, MO, USA). Samples were centrifuged at 700×g for 35 minutes at room temperature (20–25°C). The neutrophil layer was then harvested, washed once with phosphate-buffered saline (1× PBS; Biosera), and centrifuged at 200×g for 12 minutes to pellet the cells. Neutrophils were resuspended at the desired concentration, and purity consistently exceeded 98%.

##### 2. Isolation, cultivation, and characterization of human primary FLS

###### Synovial tissue-derived FLS

Synovial tissue from five controls undergoing orthopedic surgery (non-inflammatory conditions) was collected with informed consent. Tissue was rinsed with sterile PBS (Biosera), minced (~1 $mm^3$), and digested sequentially with 0.1% trypsin (Thermo Fisher Scientific) for 30 min and 0.1% type I collagenase (Sigma-Aldrich) in DMEM + 10% FBS (Biosera) for 2 hours at 37 °C under 5% $CO_2$. The cell suspension was washed and cultured in DMEM supplemented with 10% FBS (Gibco), 100 U/mL penicillin-streptomycin-amphotericin B, and 1% non-essential amino acids (Thermo Fisher Scientific). FLS were expanded and passaged at 80–90% confluence; passages 4–8 were used for experiments.

###### Synovial fluid-derived FLS

Synovial fluid from five RA and five OA patients was processed within 2 hours post-collection. Samples were diluted 1:1 with sterile PBS and centrifuged at 400×g for 10 min to recover the cellular fraction. Cell pellets were resuspended in complete DMEM and seeded in tissue culture-treated flasks. After 48 hours, non-adherent cells were removed by replacing the culture medium, while adherent cells were retained and further expanded. Cells were maintained at 37 °C in a humidified atmosphere containing 5% $CO_2$, with medium changes every 2–3 days. Adherent fibroblast-like cells were progressively enriched through serial passaging. FLS were expanded and used for subsequent experiments between passages 4 and 8.

###### FLS characterization

FLS displayed the expected spindle-shaped morphology and were confirmed by immunofluorescence staining for CD90 (THY1) and vimentin positivity and desmin negativity, consistent with a mesenchymal non-muscle phenotype (data not shown).

##### 3. RNA isolation, cDNA synthesis and RT-qPCR

Total RNA was isolated from primary FLS using TRIzol reagent (Thermo Fisher Scientific, 15596026), following the manufacturer’s protocol. Equal quantities of RNA were used for complementary DNA (cDNA) synthesis with the PrimeScript™ RT Reagent Kit (Takara, RR037A), according to the supplier’s instructions. Quantitative real-time PCR (RT-qPCR) was performed using the KAPA SYBR FAST qPCR Master Mix (2X) (KAPA Biosystems, KK4602) to measure the expression levels of Complement C3 (*C3)*, Complement Factor B (*CFB)*, Complement Factor D (*CFD)*, Vascular Cell Adhesion Molecule 1 (*VCAM1)* and Intercellular Adhesion Molecule 1 (*ICAM1)*. Expression was normalized to GAPDH, which served as the internal reference gene. Primer sequences and thermal cycling parameters are provided in **Supplementary Table 3**. Relative expression levels were calculated using the $2^{-\Delta\Delta Ct}$ method.

#### 4. Mass spectrometry-based proteomic analysis

##### RA FLS secretome analysis

RA FLS were cultured in Opti-MEM™ reduced serum medium (31985-062; Gibco) supplemented with 100 U/mL penicillin-streptomycin-amphotericin B solution. Cells were then incubated with either scrambled control (10 μM; Amyndas Pharmaceuticals) or the C3 inhibitor Cp40 (AMY-101; 10 μM; Amyndas Pharmaceuticals) for 24 hours. Following treatment, cell culture supernatants were collected and centrifuged at 300 × g for 5 minutes to remove debris. The resulting cell-free supernatants were stored at −80 °C until further use.

##### Proteomic analysis of SF-induced NET-associated proteins

SF samples were obtained from patients with OA or RA at the Orthopedic Clinic of the University General Hospital of Alexandroupolis. The study was approved by the Scientific Committee of the Hospital (approval no. 23679/30-05-2022). Neutrophils were isolated from healthy donors by double-gradient density centrifugation using Pancoll (1.119 and 1.077 g/mL; PAN-Biotech, Aidenbach, Germany) and seeded in 12-well culture plates in 800 μL of RPMI supplemented with 2% normal human serum (NHS).

Fifteen minutes after seeding, neutrophils were stimulated with 15% SF from either RA or OA patients for 3 hours. NET-associated proteins were subsequently isolated as previously described (1). Briefly, following stimulation, the culture supernatants were removed, and the cells were washed three times with fresh RPMI to remove residual unbound proteins. NETs were then digested with DNase I (10 U/mL; Boehringer, Mannheim, Germany) in RPMI for 20 minutes to release proteins associated with the NET DNA scaffold. The resulting supernatants were collected and sequentially centrifuged at 300 × g to remove intact cells and at 16,000 × g to remove cellular debris. Cell-free supernatants were subsequently transferred to conical centrifuge tubes and supplemented with absolute ethanol and SDS (2%) prior to protein extraction.

##### Sample Preparation

Protein samples were prepared using the single-pot, solid-phase-enhanced sample preparation (SP3) protocol. Samples were subjected to alkylation with 10 mg/mL iodoacetamide for 15 min in the dark. Subsequently, 20 µg of paramagnetic beads (1:1 mixture of hydrophilic and hydrophobic Sera-Mag carboxylate-modified beads; Cytiva) were added to each sample in the presence of 50% ethanol. Proteins were allowed to bind to the beads for 5 min, followed by magnetic separation and successive washing steps to remove interfering substances. Specifically, the beads were washed twice with 80% ethanol and once with 100% acetonitrile (Fisher Chemical). Bead-bound proteins were digested overnight at 37°C under continuous shaking (1,200 rpm; Eppendorf ThermoMixer) using 0.5 µg of MS-grade trypsin/Lys-C (Promega) in 100 mM triethylammonium bicarbonate (TEAB) buffer. The following day, peptide-containing supernatants were collected and subjected to an additional purification step using a modified SP3 clean-up protocol. The purified peptides were resuspended in mobile phase A (0.1% formic acid in water), sonicated, and quantified by measuring absorbance at 280 nm using a NanoDrop spectrophotometer.

##### LC-MS/MS Analysis

Peptide samples were analyzed by liquid chromatography–tandem mass spectrometry (LC–MS/MS) using a Dionex Ultimate RSLC system coupled online to a Q Exactive HF-X Orbitrap mass spectrometer (Thermo Scientific). Peptides were directly injected onto a 25-cm analytical C18 column (PepSep, 1.9-µm particles, 75-µm inner diameter; Bruker) and separated using a 60-min chromatographic method. The mobile-phase gradient started at 7% buffer B (0.1% formic acid in 80% acetonitrile) and increased to 35% over 40 min, followed by an increase to 45% over 5 min and subsequently to 99% over 0.5 min. The gradient was then maintained at 99% buffer B for an additional 14.5 min. The flow rate was set to 400 nL/min during sample loading and reduced to 250 nL/min during chromatographic separation. Full-scan MS spectra were acquired in positive-ion profile mode over an *m/z* range of 375–1,400, at a resolving power of 120,000, an automatic gain control (AGC) target of $3 \times 10^6$, and a maximum injection time of 60 ms. Data-independent acquisition (DIA) was subsequently performed using 8-Th isolation windows (39 scan cycles), at a resolving power of 15,000, an AGC target of $3 \times 10^5$, a maximum injection time of 22 ms, and a normalized collision energy (NCE) of 26. Two technical replicates were acquired for each biological sample.

##### Proteomic data processing and statistical analysis

Raw MS data were analyzed using DIA-NN (v2.3.0) in library-free mode against the *Homo sapiens* reference proteome and DIA-NN contaminant database (20,747 entries; downloaded December 12, 2024), allowing up to two missed cleavages. Protein quantification was performed using QuantUMS in high-precision mode with generic scoring. An experiment-specific spectral library was generated and used for data reanalysis. Variable modifications included methionine oxidation, deamidation, and protein N-terminal acetylation, while cysteine carbamidomethylation was set as a fixed modification. N-terminal methionine excision and match-between-runs (MBR) were enabled, and precursor and protein group identifications were filtered at 1% FDR.

Statistical analysis was performed using Perseus (v1.6.15.0). Protein intensities were $\log_2$-transformed, and proteins with ≥70% valid values in at least one group were retained. Missing values were imputed from a normal distribution. Statistical significance was assessed using Student’s *t*-test or ANOVA, with permutation-based FDR correction for multiple testing. For the comparative analysis of NET-associated proteomes, differential protein abundance between RA SF- and OA SF-stimulated neutrophils was visualized using a volcano plot, applying an FDR threshold of 0.2 and an $S_0$ parameter of 0.1. Proteins meeting these criteria and exhibiting increased abundance in RA SF-induced NET preparations were classified as enriched in the RA condition.

#### 5. Immunofluorescence staining and confocal microscopy in human FLS and synovial tissue sections

Primary FLS were seeded into 8-well chambered slides (80807; Ibidi) as previously described (2). Cells were allowed to adhere overnight, fixed and stained with primary antibodies against C3/C3a (mouse mAb; 1:200; clone K13/16; ab36385; Abcam), C3aR (rabbit mAb; 1:250; clone HL2831; MA5-56616; Thermo Fisher Scientific), ICAM-1 (mouse mAb; 1:250; ab2213; Abcam), VCAM-1 (mouse mAb; 1:150; clone BB16-V1; BBA5; R&D Systems), fibronectin (FN1; mouse mAb; 1:200; MAB1918; R&D Systems), laminin subunit alpha-4 (LAMA4; rabbit pAb, 1:100; PA5-112926; Thermo Fisher Scientific), and vimentin (rabbit mAb; 1:250; ab92547; Abcam).

Cell membranes were visualized using the fluorescently labeled CellMask™ Deep Red Actin Tracking Stain (1:1000; A57245; Thermo Fisher Scientific), and CellMask™ Orange Actin Tracking Stain (1:1000; A57244; Thermo Fisher Scientific). Secondary detection was performed with CF488A-conjugated goat anti-mouse IgG (20956; Biotium) and CF594-conjugated goat anti-rabbit IgG (20955; Biotium). Nuclei were counterstained with DAPI mounting medium (50011; Ibidi). Isotype-matched controls were included in all staining procedures.

For FLS-neutrophil co-cultures, F-actin and plasma membranes were visualized using fluorescent CellMask™ Orange Actin Tracking Stain (1:1000; A57244; Thermo Fisher Scientific. Neutrophils were identified with an anti-neutrophil elastase (NE) antibody (mouse mAb, 1:200, ab254178; Abcam) and CF488A-conjugated secondary antibody (20956; Biotium).

Quantitative analysis of neutrophil morphology was performed using ImageJ software (ImageJ for Windows, version 1.53k), following previously described ImageJ-based cell segmentation and morphometric analysis approaches (3). Individual neutrophils were outlined, and cell area ($\mu m^2$) and perimeter (µm) were quantified. All measurements were performed independently by two investigators blinded to the experimental conditions. 3D image reconstruction was also performed in ImageJ to confirm neutrophil adhesion, spreading and direct cell-cell interactions with FLS.

Synovial tissue biopsy specimens were evaluated histologically and processed for immunofluorescence analysis. In brief, 3-µm-thick cross-sections from paraffin-embedded synovial biopsies were deparaffinized and rehydrated using standard protocols. Nonspecific binding was blocked with 2% normal goat serum in 2% BSA-PBS. Tissue sections were then incubated with primary antibodies against C3/C3a (mouse mAb, 1:200, clone K13/16, ab36385; Abcam), C3aR (rabbit mAb; 1:250; clone HL2831; MA5-56616; Thermo Fisher Scientific), MPO (goat pAb; 1:100; AF3667; R&D Systems), vimentin (goat pAb; 1:100; AF2105; R&D Systems), CD90 (mouse mAb; 1:200; NBP2-37330, Novus Biologicals), CD90 (rabbit mAb; 1:200; ab307736; abcam), NE (rabbit pAb; 1:150; ab68672; abcam), and CD31 (rabbit mAb; 1:200; ab76533; abcam). After extensive washing in PBS (1×), sections were incubated with Drop-n-Stain CF488A goat anti-mouse IgG (H+L) or Drop-n-Stain CF594 goat anti-rabbit IgG (H+L), or CF647 donkey anti-goat IgG (H+L), highly cross-adsorbed secondary antibodies (Biotium). Nuclei were counterstained with DAPI, and sections were mounted for imaging.

Imaging was performed using a Nikon Eclipse Ti2 inverted microscope (Nikon Europe B.V., Amsterdam, The Netherlands) equipped with the CrestOptics X-Light V3 spinning disk system. Image acquisition was carried out using CFI Plan Apochromat Lambda D 40× (0.95 NA) air objective and CFI Plan Apochromat Lambda D 60× (1.42 NA) oil objective. Images were captured with a Kinetix sCMOS camera (Teledyne Photometrics, Tucson, AZ) and the set up was controlled by NIS-Elements AR Microscope Imaging software version 6.20.01 (Nikon Europe B.V., Amsterdam, The Netherlands). Experiments were conducted at the Bioimaging Facility of the Democritus University of Thrace (Bioimaging-DUTH).

#### 6. C3a ELISA

C3a levels were quantified in cell culture supernatants and plasma samples using a human C3a ELISA kit (HK354; Hycult Biotech, Uden, Netherlands), according to the manufacturer’s instructions.

#### 7. CitH3 ELISA

To quantify NET formation, levels of CitH3 were measured in cell-free co-culture supernatants using a commercially available ELISA kit (501620; Cayman Chemical), following the manufacturer’s instructions. Briefly, after co-culture of RA FLS with control neutrophils, supernatants were collected, centrifuged to remove cell debris, and stored at -80 °C until analysis. Absorbance was measured at 450 nm using a microplate reader.

#### 8. Quantification of extracellular DNA release by Sytox™ Green dye

Extracellular DNA release in FLS-neutrophil co-cultures was quantified using the Sytox™ Green dye (S720; Thermo Fisher Scientific), which selectively binds extracellular nucleic acids. The cell free supernatants were incubated with Sytox™ Green dye at a 1:1000 dilution for 10 min at RT in the dark. Fluorescence intensity, reflecting extracellular DNA content, was measured using a PerkinElmer EnSpire multimode microplate reader (Waltham, MA, USA) with excitation and emission wavelengths set at 485 nm and 520 nm, respectively. Fluorescence values were reported as relative fluorescence units (RFU). Appropriate controls were included in each experiment.

#### 9. *In vitro* transwell migration assay (chemotaxis assay)

Neutrophil chemotaxis was evaluated using a fluorometric 96-well QCM™ Chemotaxis Cell Migration Assay (3 μm pore size inserts; ECM515, Merck Millipore) according to the manufacturer’s instructions. The lower chambers were filled with either supernatants from OA or RA FLS or SF samples from OA and RA patients, diluted to 10% in low-serum complete DMEM. Freshly isolated peripheral blood neutrophils from healthy donors ($0.2–2 \times 10^6$ cells/mL) were suspended in low-serum complete DMEM and added to the upper chambers. After incubation for 2.5 hours at 37 °C in a humidified 5% $CO_2$ atmosphere, neutrophil migration was quantified by measuring fluorescence at 480/520 nm using a PerkinElmer Enspire microplate reader (Waltham, MA, USA). Migration toward SF samples and FLS supernatants was assessed in five independent experiments, using neutrophils from different healthy donors.

To investigate the role of C5a-C5a receptor (C5aR) in neutrophil chemotaxis, RA FLS supernatants and RA SF samples were pre-treated with a C5a receptor antagonist (C5aRa/PMX-53; 10 μM) for 30 minutes at 37 °C. A scrambled peptide (10 μM) was used as a negative control. Treated supernatants or SF samples were then used in the lower chambers as chemoattractants, and neutrophil migration was assessed as described above.

### Supplementary figures

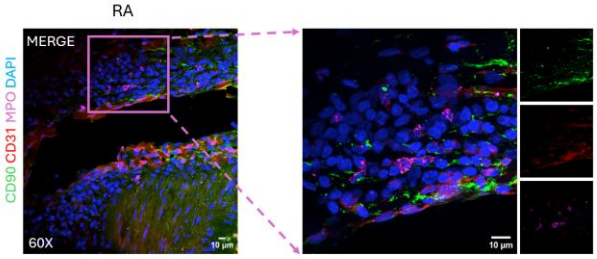



***Figure S1. Spatial distribution of FLS, endothelial cells, and neutrophils in RA synovial tissue. (A)*** *Representative confocal image of RA synovial tissue stained for CD90 (green), CD31 (red), MPO (magenta), and nuclei (DAPI, blue). Images were acquired at 60× magnification; a zoomed-in inset of the same field (1024 × 1024-pixel acquisition) is shown to highlight cellular localization. Scale bar: 10 μm.*

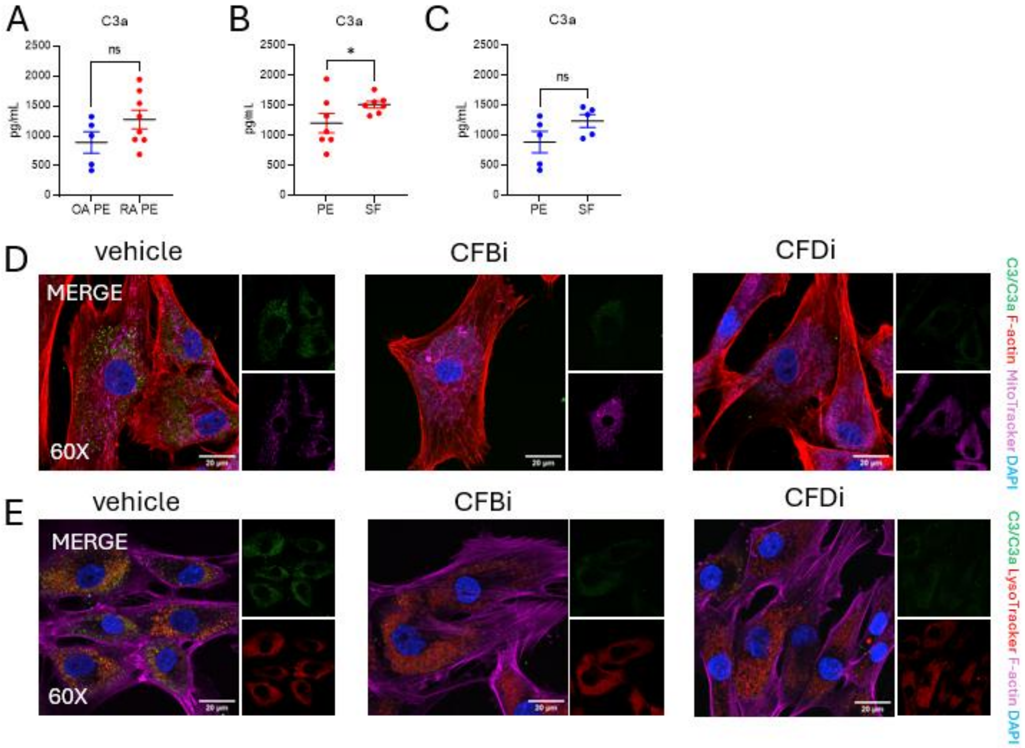



***Figure S2. C3a levels in plasma and synovial fluid and intracellular localization of C3/C3a in RA FLS. (A)*** *C3a protein levels measured by ELISA in EDTA plasma (PE) from OA and RA donors.* ***(B)*** *C3a protein levels measured by ELISA in RA PE and corresponding RA SF samples.* ***(C)*** *C3a protein levels measured by ELISA in OA PE and corresponding OA SF.* ***(D)*** *Representative confocal single z-planes images of RA FLS treated with vehicle, factor B inhibitor (CFBi), or factor D inhibitor (CFDi) and stained for C3/C3a (green), F-actin (red), MitoTracker (magenta), and nuclei (blue).* ***(E)*** *Representative confocal single z-plane images of RA FLS treated with vehicle, CFBi, or CFDi and stained for C3/C3a (green), F-actin (magenta), LysoTracker (red), and nuclei (blue). Panel A was analyzed using an unpaired parametric t-test; panels B and C using paired parametric t-tests. Data are presented as mean ± SEM.* $*p < 0.05$; *ns, not significant.*

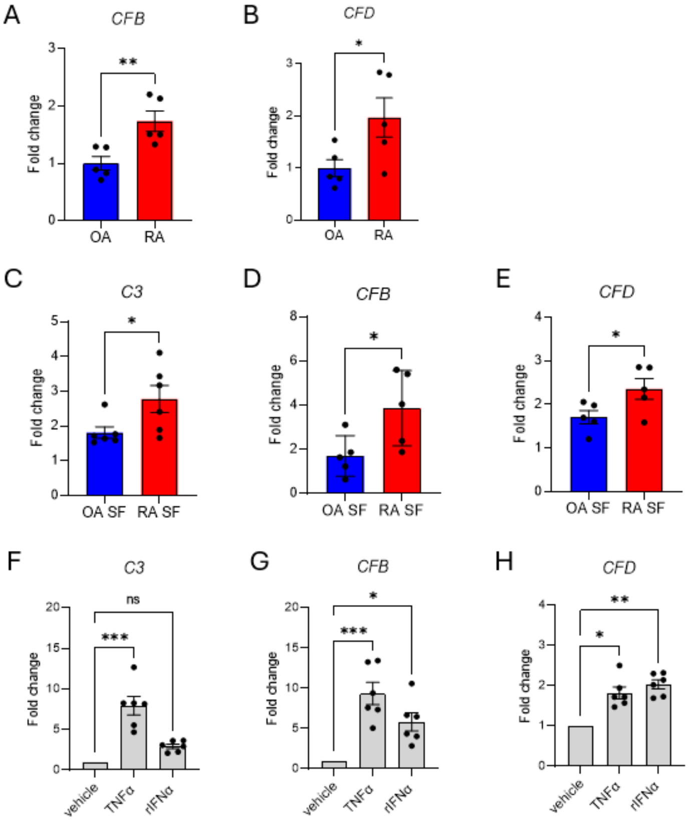


***Figure S3. Inflammatory cues in RA upregulate the expression of alternative pathway complement components.*** *(**A–B**) CFB (A) and CFD (B) expression in OA and RA FLS, expressed as fold change relative to the mean of the OA FLS. (**C-E**) C3 (C), CFB (D) and CFD (E) expression in OA and RA SF, expressed as fold change relative to the mean of the OA SFs. (**F–H**) C3 (F), CFB (G), and CFD (H) expression in control FLS stimulated with vehicle, tumor necrosis factor-α (TNFα), or interferon-α (IFNα), expressed as fold change relative to vehicle-treated cells. Panels A, B, D, and E were analyzed using an unpaired parametric t-test; panel C using an unpaired non-parametric Mann-Whitney test; and panels F–H using a Kruskal-Wallis test with multiple comparisons. Data are presented as mean ± SEM.* *$p < 0.05$, **$p < 0.01$, ***$p < 0.001$.

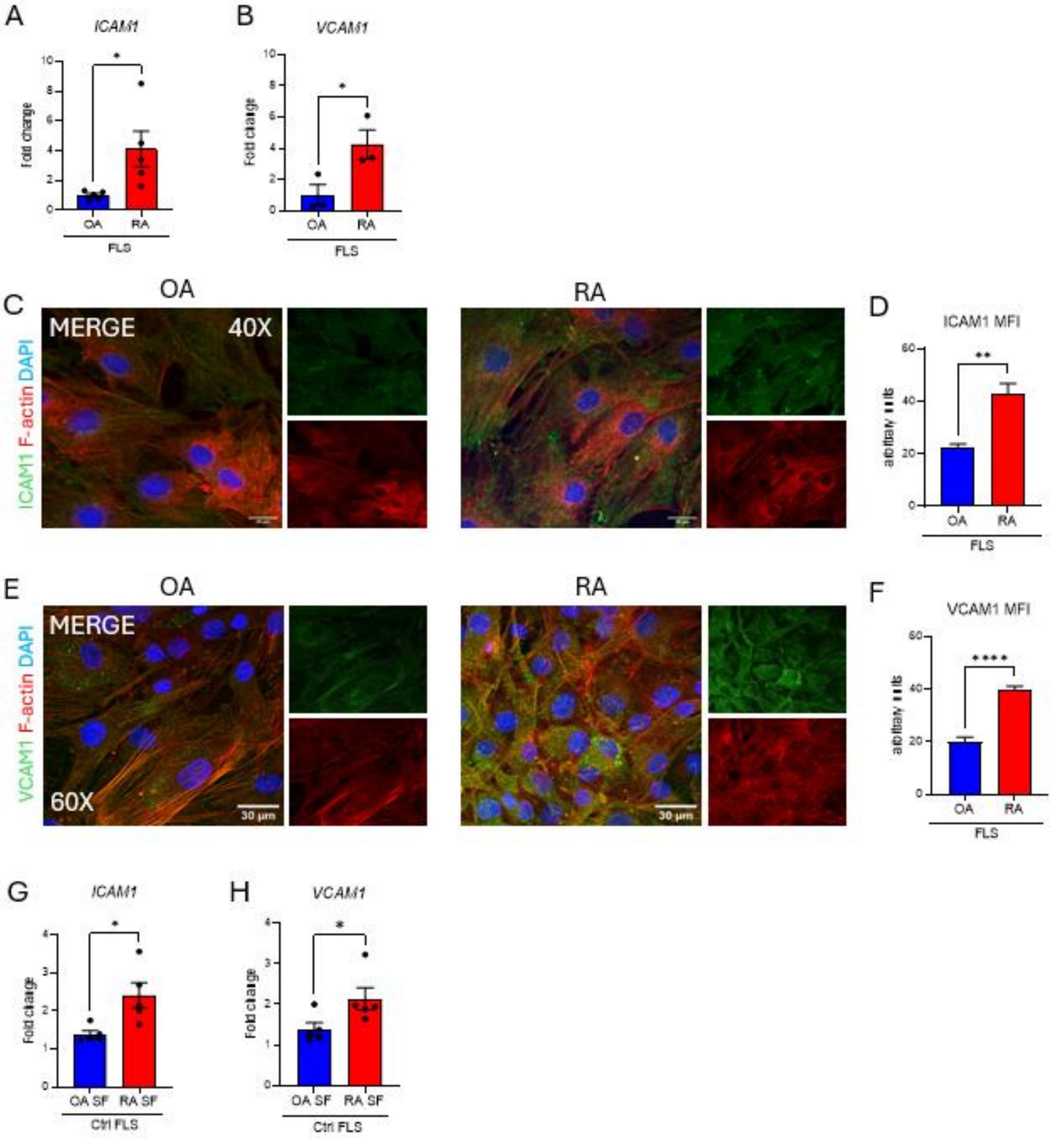



***Figure S4. Enhanced ICAM-1 and VCAM-1 expression characterizes the activated RA FLS phenotype associated with leukocyte interaction.*** *(**A, B**) Quantification of ICAM1 (A) and VCAM1 (B) mRNA expression in OA and RA FLS, expressed as fold change relative to the mean of OA FLS. (**C**) Representative confocal immunofluorescence images of OA and RA FLS stained for ICAM-1 (green), F-actin (red), and nuclei (DAPI, blue), acquired at 40× magnification. Images are representative of four independent experiments; scale bar: 20 µm. (**D**) Quantification of ICAM-1 MFI from the images shown in (C). (**E**) Representative confocal immunofluorescence images of OA and RA FLS stained for VCAM-1 (green), F-actin (red), and nuclei (DAPI, blue), acquired at 60× magnification. Scale bar: 30 µm. (**F**) Quantification of VCAM-1 MFI from the images shown in (E). **(G, H)** Quantification of ICAM1 (G) and VCAM1 (H) mRNA expression in control FLS stimulated with OA or RA SF, expressed as fold change relative to the OA SF-treated condition. Panels A, B, D, F, G, and H were analyzed using unpaired two-tailed Student's t-tests. Data are presented as mean ± SEM.* *$p < 0.05$, **$p < 0.01$, ****$p < 0.0001$.

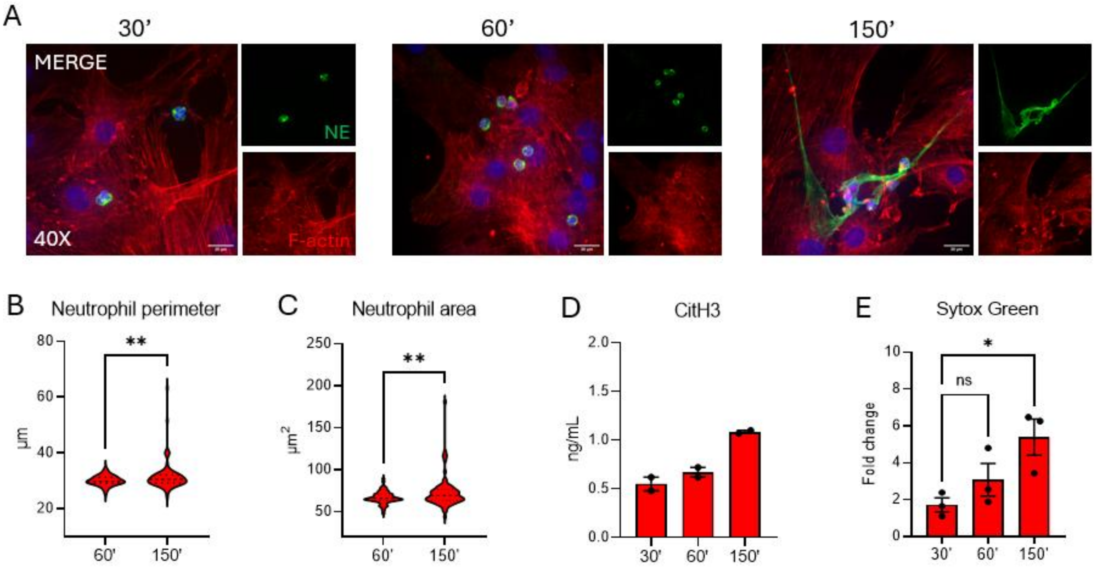


***Figure S5. Time-dependent neutrophil activation and NET formation during co-culture with RA FLS. (A)*** *Representative confocal images of control PMNs co-cultured with RA FLS for 30, 60, or 150 min. Neutrophils are labeled with neutrophil elastase (NE, green), F-actin is shown in red, and nuclei in blue. Images were acquired at 40× magnification; scale bar: 20 µm.* ***(B–C)*** *Quantification of neutrophil perimeter (B) and cell area (C) at 60- and 150-min following co-culture with RA FLS.* ***(D)*** *Levels of CitH3 in supernatants collected from PMNs co-cultured with RA FLS at the indicated time points.* ***(E)*** *Extracellular DNA release quantified by Sytox Green and expressed as fold change relative to the 30-min time point. Panels B and C were analyzed using the Wilcoxon matched-pairs signed-rank test; panel E using the Friedman test with post hoc multiple-comparisons correction. Data are presented as mean ± SEM. Images are representative of three independent experiments. Statistical significance is indicated as* $*p < 0.05$, $**p < 0.01$.

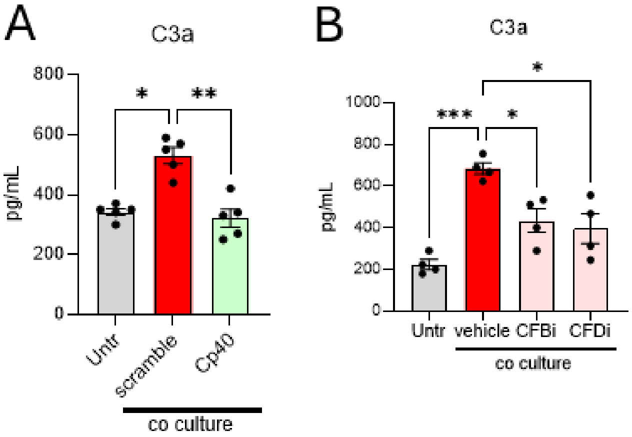


***Figure S6. Effect of treatment with Cp40, CFBi and CFDi on C3a levels in cell culture supernatants.*** *(**A**) C3a protein levels measured by ELISA in supernatants from RA FLS- PMN co-cultures treated with scrambled peptide or the C3 inhibitor Cp40, compared to RA FLS monocultures. (**B**) C3a protein levels measured by ELISA in co-culture supernatants treated with vehicle, a complement factor B inhibitor (CFBi), or a complement factor D inhibitor (CFDi). Data are presented as mean ± SEM. Panel A was analyzed using a paired two-tailed Student’s t test; Panel B was analyzed using repeated-measures (RM) one-way ANOVA,*

*followed by multiple-comparisons post hoc testing. Statistical significance is indicated as* $*p < 0.05$, $**p < 0.01$, $***p < 0.001$.

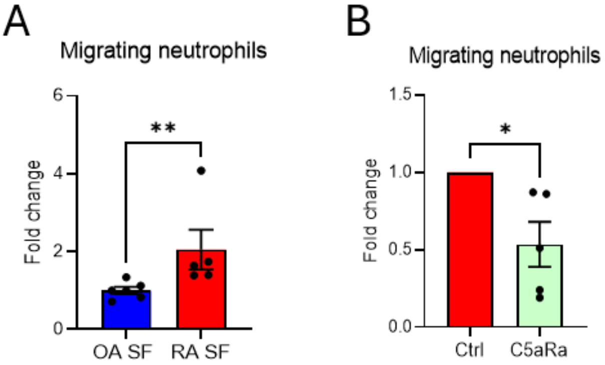



***Figure S7. RA SF promotes neutrophil chemotaxis through C5aR signaling.*** *(**A**) Transwell chemotaxis assay showing neutrophil migration toward OA or RA SF. Data are expressed as fold change relative to the mean of the OA SF group. (**B**) Transwell chemotaxis assay showing neutrophil migration toward RA SF in the presence of scrambled control (Ctrl) or the C5a receptor antagonist (C5aRa). Data are presented as fold change relative to the vehicle control (Ctrl) group. Data are presented as mean ± SEM. Panels A and B were analyzed using an unpaired two-tailed Mann–Whitney U test. Statistical significance is indicated as* $*p < 0.05$, $**p < 0.01$.

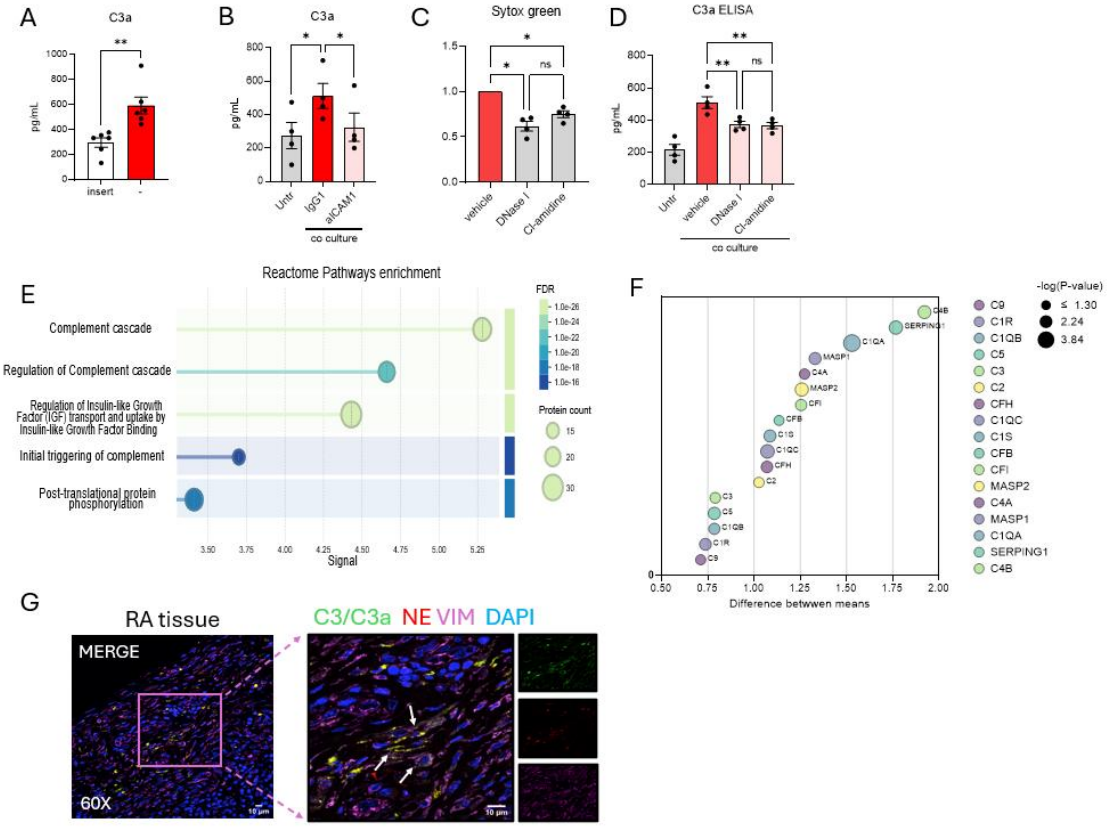



***Figure S8. Complement activation and C3a generation in neutrophil-fibroblast interaction.*** *(**A**) C3a protein levels measured by ELISA in supernatants from RA FLS cultured alone or co-cultured with PMNs in the presence or absence of a transwell insert. (**B**) C3a protein levels in*

*co-culture supernatants in the presence of control IgG or ICAM-1 blockade. (**C**) Extracellular DNA release quantified using Sytox Green in RA FLS–PMN co-cultures treated with vehicle, DNase I, or the pan-PAD inhibitor Cl-amidine. Data are expressed as fold change relative to vehicle-treated co-cultures. (**D**) C3a protein levels measured by ELISA in supernatants from RA FLS-PMN co-cultures treated with vehicle, DNase I, or the pan-PAD inhibitor Cl-amidine, compared with RA FLS monocultures. (**E**) Reactome pathway enrichment analysis of proteomic data from RA SF–induced NETs using the STRING database. (**F**) Bubble plot illustrating the differential abundance of complement cascade proteins detected in RA SF-induced NETs by proteomic analysis. The x-axis indicates the difference between means, the y-axis represents –log(p-value), and bubble size corresponds to statistical significance. (**G**) Representative confocal microscopy images of RA synovial tissue stained for C3/C3a (green), neutrophil elastase (NE; red), vimentin (VIM; magenta), and nuclei (DAPI; blue). The boxed region in the merged image is shown at higher magnification; arrowheads indicate representative areas of C3/C3a staining associated with NE- and Vimentin-positive cells. Images were acquired at 60× magnification. Panel A was analyzed using a paired two-tailed Student’s t test; panels B, C, and D were analyzed using repeated-measures (RM) one-way ANOVA, followed by multiple-comparisons post hoc testing. Data are presented as mean ± SEM. Statistical significance is indicated as* $*p < 0.05$, $**p < 0.01$.

### Supplementary tables

**Table S1. Differential gene expression analysis of FLS from RA and OA patients.** Differentially expressed genes identified by Wilcoxon rank-sum testing of published single-cell RNA-sequencing data from RA and OA FLS. The table includes gene names, average $\log_2$ fold changes, percentages of expressing cells, and raw and adjusted p-values.

**Table S2. Differential gene expression analysis of $C3^+$ and $C3^-$ RA FLS.** Differentially expressed genes identified by comparing $C3^+$ and $C3^-$ FLS from RA synovium, including complement-associated genes and adhesion-related genes. The table presents gene names, average $\log_2$ fold changes, percentages of expressing cells, and raw and adjusted p-values.

**Table S3**. Primer sequences and RT-qPCR conditions

| Gene | Primer[1] | Primer sequence | RT-qPCR conditions[2] |
| --- | --- | --- | --- |
| *GAPDH* | Forward: | 5′ AGGTGGTCTCCTCTGACTTC 3′ | 1. 52°C for 5 min<br>2. 95°C for 2 min<br>3. 35 cycles of:<br>• 95°C for 15 sec<br>• 56°C for 20 sec<br>• 70°C for 5 sec<br>4. 52°C for 5 min<br>5. Melting curve analysis |
| | Reverse: | 5′ CTGTTGCTGTAGCCAAATTCG 3′ | |
| *ICAM1* | Forward: | 5′ AACCTTCCTCACCGTGTACTG 3′ | |
| | Reverse: | 5′ CTCCACCTGGCAGCGTAG 3′ | |
| *VCAM1* | Forward: | 5′ GACTCCGTCTCATTGACTTGC 3′ | |
| | Reverse: | 5′ CATTCGTCACCTTCCCATTCAG 3′ | |
| *C3* | Forward: | 5′ GGGGAGTCCCATGTACTCTATC 3′ | 1. 52°C for 5 min<br>2. 95°C for 2 min<br>3. 35 cycles of:<br>• 95°C for 15 sec<br>• 58°C for 20 sec<br>• 70°C for 5 sec<br>4. 52°C for 5 min<br>5. Melting curve analysis |
| | Reverse: | 5′ GGAAGTCGTGGACAGTAACAG 3′ | |
| *CFB* | Forward: | 5′ GCGATCTGTGACAACGGAG 3′ | |
| | Reverse: | 5′ GCTGTCTTCAAGGCGGTACT 3′ | |
| *CFD* | Forward: | 5′ GACACCATCGACCACGACC 3′ | |
| | Reverse: | 5′ GCCACGTCGCAGAGAGTTC 3′ | |

[1]Oligonucleotide primers were designed using Beacon Designer™ ver. 4.0.

[2]Real-time qPCR was performed using SYBR® Green RT-qPCR master mix (2x) (KAPA Biosystems) on Eco 48 Real-time qPCR (PCRmax Eco 48).

### Supplementary References


1. Urban CF, Ermert D, Schmid M, Abu-Abed U, Goosmann C, Nacken W, et al. Neutrophil extracellular traps contain calprotectin, a cytosolic protein complex involved in host defense against Candida albicans. PLoS Pathog. 2009 Oct;5(10):e1000639. doi:10.1371/journal.ppat.1000639 PubMed PMID: 19876394; PubMed Central PMCID: PMC2763347.

2. Papadimitriou E, Natsi AM, Tsironidou V, Eftalitsidis E, van der Linden M, Waaijenberg K, et al. Immunothrombosis promotes the interaction between neutrophils and synovial fibroblasts in rheumatoid arthritis. Transl Res. 2026 Sep;295:82–94. doi:10.1016/j.trsl.2026.06.009 PubMed PMID: 42276163.

3. Schwendy M, Unger RE, Bonn M, Parekh SH. Automated cell segmentation in FIJI® using the DRAQ5 nuclear dye. BMC Bioinformatics. 2019 Jan 18;20(1):39. doi:10.1186/s12859-019-2602-2 PubMed PMID: 30658582; PubMed Central PMCID: PMC6339324.
